# An expanded amplicon-based (DRAG2) surveillance of *Plasmodium falciparum* drug resistance and antigen diversity in the Centre region of Cameroon

**DOI:** 10.64898/2026.12.22.26371161

**Authors:** Belta Fotabong Atabonglefac, Honore Awanakam Awanakam, Jimmy Loic Takendong Keumo, Alexandria JR Harrott, Raymond Ngomdjum Tabue, Khadim Gueye, Jean-Paul Kengne Chedjou, Jam Glenn-Collins Tukongmu, Philomina Gwanmesia, Francine Ntoumi, Leonard Nkah Numfor, Veronique Beng Penlap, Wilfred Fon Mbacham, Rose Gana Leke, Stephen Mbigha Ghogomu, Lawrence Ayong, Cristina Ariani, Lucas Amenga-Etego, Jude Daiga Bigoga, William L. Hamilton, Francis Zeukeng

## Abstract

**Background:** The drug resistance and antigen (DRAG) multiplex amplicon sequencing panel constitutes an integrated tool designed to support large-scale malaria molecular surveillance across endemic regions. We employed the DRAG2 multiplex amplicon-sequencing panel to track antimalarial drug resistance mechanisms and vaccine target diversity across rural and urban settings in the Centre region of Cameroon.

**Methods:** A total of 1,288 clinical samples (DBS and whole-venous blood-VB) were screened for malaria diagnosis in urban Yaounde health districts (HD) and rural Mfou communities. 241 confirmed *P. falciparum* isolates were submitted to the DRAG2 multiplex amplicon sequencing workflow on the MinION platform, and the resulting sequence data were analyzed through the Nano-Rave pipeline to investigate integrated antimalarial drug resistance mechanisms and vaccine target genetic diversity.

**Results:** Malaria prevalence varied between urban (18.95%, 145/765) and rural (34.61%, 181/523) settings in the Centre region. Submicroscopic cases were rare among the study populations in both study sites with infections caused by *P. falciparum, P.malariae* and *P. ovale.* The DRAG2 panel successfully detected all targeted *P. falciparum* molecular markers in all clinical parasitemia in VB samples and indicated a minimum parasitemia threshold of 40p/ul for DBS. Thirteen non-synonymous functional mutations were significantly found across targeted drug resistance markers including *pfcrt* (k76T), *pfdhfr* (C59R, N51I, S108N, and I164L), *pfdhps* (A437G, S436A, and S436F) and *pfmdr1* (N86Y, Y184F, S1034C, N1942D and D1246Y), with no *pfkelch-13* detected mutation. The prevalence of these mutations was higher in urban Yaounde HDs than in rural Mfou HD, with similar frequencies observed in both DBS and VB samples. The dominant *pfdhfr* and *pfdhps* haplotypes were respectively IRNI (47% in Yaounde and 31% in Mfou) and SGKAA (46% in Yaounde and 36% in Mfou). Inference of anti-malarial drug susceptibility and resistance profiles based upon SNP genotypes revealed a high prevalence of resistance to pyrimethamine and sulfadoxine (SP), and full susceptibility to chloroquine and artemisinin. The *pfcsp* vaccine target showed 1,928 variants (1,804 SNPs, 124 INDELs) in its C terminal region. Key Th2R substitutions included S301N, N321K, K317E, K314Q, E318K, K322T, E318Q, N298K, and L327I, while Th3R displayed N352D, E357Q, D359N, and A361E missense mutations. *Pfmsp2* diversity was also higher in urban Yaounde (3,073 SNPs, 87 INDELs) than in rural Mfou (625 SNPs, 113 INDELs).

**Conclusion:** The findings support the use of the DRAG2 sequencing panel for simultaneous detection of drug resistance markers and vaccine antigen diversity in routine malaria surveillance in Cameroon. The results further support the adoption of Artemisinin-based combinations to overcome SP resistance in *P. falciparum* malaria endemic regions.

## BACKGROUND

Despite substantial gains in malaria control over the past 20 years, the disease remains a huge public health problem affecting 282 million of the world population in 2024, particularly people living in resource-limited settings in sub-Saharan Africa, which accounted for 95% global malaria deaths [1]. Cameroon ranks among the eleven WHO high burden to high impact (HBHI) countries accounting for 2.1% and 2.2% of global malaria cases and deaths respectively [1]. Despite this, Cameroon is relatively under-represented in global malaria parasite genomic datasets, accounting for only 0.88% of global parasite data uploaded in the latest MalariaGEN pf8 dataset [2]. This situation emphasizes the country’s importance for global malaria control and epidemiology. As countries intensify malaria control and elimination strategies, molecular surveillance has become essential for tracking parasite evolution, monitoring drug and insecticide resistance, and guiding evidence-based policy [3].

The emergence and spread of antimalarial drug resistance threaten the efficacy of Artemisinin-based combination therapies (ACTs), the primary treatment regimens for malaria control in most endemic countries [4–7]. Mutations in key parasite genes such as chloroquine resistance transporter *(crt),* dihydrofolate reductase-thymidylate synthase *(dhfr),* dihydropteroate synthetase *(dhps),* multidrug resistance protein 1 *(mdr1),* and the *Kelch-*propeller protein encoding for artemisinin-associated resistance (*kelch13*), have been linked with reduced drug susceptibility and treatment failure in *P. falciparum* infections [8,9]. Strengthening surveillance tools is essential to prevent the establishment and spread of resistant parasite lineages. *Plasmodium* antigenic diversity in addition to drug resistance mechanisms play an important role in malaria epidemiology, influencing parasite directed immunity, vaccine performance, and the reliability of parasite molecular diagnostic tools [10]. Genetic variation in key parasite antigens such as the circumsporozoite protein (*csp*) gene targeted by the recent malaria vaccines RTS,S and R21, and the surface antigens such as merozoite surface proteins (*msp1/2*), affects parasite recognition by host immune responses and can undermine the effectiveness of candidate vaccines [11,12]. Antigenic variation also influences diagnostic performance, particularly in regions where parasite populations exhibit high genetic heterogeneity. However, antigen surveillance in most malaria endemic countries such as Cameroon remains limited, with only few studies integrating antigenic markers into routine molecular monitoring systems [10–14] to support decision-making in the national malaria control program.

High-throughput Next Generation Sequencing (NGS) methods are being increasingly applied to explore malaria parasite surveillance in WHO reported endemic countries [3, 15–19]. Targeted multiplexed amplicon sequencing panels progressively constitute a powerful and cost-effective alternative to whole-genome sequencing for malaria parasite genomic surveillance. Several targeted amplicon sequencing panels have been developed to support large-scale malaria molecular surveillance across endemic regions. For instance, the SpotMalaria panel [20] pioneered high throughput multiplexed amplicon sequencing for *P. falciparum*, enabling global monitoring of drug resistance markers and population structure; the *Pf*-AmpliSeq platform [21] and *Pf*-SMART [22] expanded multiplexed deep sequencing capacity for public health programs, providing robust detection of resistance mutations in low density infections; more recently, the NOMADS Minimum Viable Panel (MVP) [ 13] approach enabled rapid continental genomic surveillance using targeted nanopore sequencing of antimalarial resistance markers, *P. falciparum* histidine-rich protein (*pfhrp2/3*) genes and vaccine targets; and lastly, the DRAG1/DRAG2 panels [15,23] integrated drug resistance loci with antigenic and species detection markers, offering a unified approach for surveillance of treatment efficacy, immune evasion, and diagnostic performance. Additional tools have recently emerged for *P. vivax* including the PvGTSeq and PvCRiSP panels [24] that provided comprehensive and minimal amplicon solutions, respectively, supporting drug resistance monitoring, population genomics, and recurrence analysis in *P. vivax.* Few panels such as the amp-seq targeted panel [25] have also been designed to enable simultaneous mosquito species identification and insecticide resistance monitoring in Anopheles. Altogether, the avenue of these tools demonstrates the rapid evolution of targeted sequencing approaches and highlights the need for region specific validation of new panels such as DRAG1/DRAG2 in clinical settings. DRAG1/DRAG2 uniquely integrates both drug-resistance loci and highly polymorphic antigenic markers in *P. falciparum*, enabling simultaneous surveillance of treatment efficacy, vaccine-relevant diversity and parasite species and multiplicity of infections [15, 23]. This tool has not been optimized for non-falciparum parasites. DRAG1/DRAG2 is specifically optimized for Nanopore sequencing, providing rapid turnaround, field-deployable workflows, and real-time variant calling which are capabilities only available in NOMADS MVP panel, and absent in SpotMalaria, *Pf*-SMART and *Pf*-AmpliSeq, which all rely on Illumina sequencing platforms. Furthermore, DRAG1/DRAG2 is designed and validated for endemic African settings, with robust performance on dried blood spots, whole-blood and low parasitemia samples [15, 23].

In its second iteration, the DRAG2 multiplexed amplicon sequencing panel was expanded to include seven amplicons targeting five key drug resistance markers (*pfcrt-n, pfcrt-c, pfmdr1 n, pfmdr1 c, pfkelch13, pfdhfr, pfdhps*), three highly polymorphic vaccine relevant antigen loci (*pfmsp1, pfmsp2, pfcsp*), and one species detection locus (*18ssrRNA*) [23]. Irrespective of its broadened genomic coverage, the applicability of DRAG2 to clinical *Plasmodium* samples from endemic regions has not yet been fully assessed for routine malaria molecular surveillance. Despite ongoing control efforts, many regions of Cameroon still lack systematic and high-resolution molecular surveillance systems, resulting in fragmented datasets and limited capacity to detect early signals of antimalarial resistance or antigenic diversity in the deployed vaccines. This study employed the DRAG2 multiplex amplicon-sequencing panel to track antimalarial drug resistance mechanisms and vaccine target diversity across rural and urban settings in the Centre region of Cameroon, and to generate high-quality data for decision-making in national malaria control.

## METHODS

### Assay design

We employed the DRAG2 multiplexed amplicon-sequencing panel, an expanded version of DRAG1 developed in Girgis *et al*. [15] to monitor antimalarial drug resistance mechanisms and antigen diversity in clinical *P. falciparum* samples. The DRAG2 panel encompasses key *P. falciparum* molecular targets including drug-resistance markers (*pfcrt-n, pfcrt-c, pfmdr1-n, pfmdr1-c, pfkelch13, pfdhfr, pfdhps*), highly polymorphic vaccine-relevant antigen loci (*pfmsp1, pfmsp2, pfcsp*), and a parasite species-detection locus (18ssrRNA) based upon SNP-differentiation [23]. DRAG2 is multiplexed in two independent PCR assays to reduce risks of primer interactions and increase target specificity. The two panels include DRAG2A which encompasses *pfcrt-C, pfdhfr, pfmdr1-N, pfkelch 13* and *pf18ssrRNA* targets; and DRAG2B comprising pf*crt-N, pfdhps, pfmdr1-C, csp* and *pfmsp2* targets. Assay validation was performed on gDNA extracts from *pf18ssrRNA* positive dried blood spots on Whatman filter papers (DBS) and clinical venous blood (VB) samples. Amplicon sets from DRAG2A and DRAG2B were pooled to constitute a composite sample that was purified using Agencourt XP Ampure beads and sequenced on a MinION Mk1B ONT device using the Ligation sequencing amplicons Native Barcoding Kit 24V14 (SQK-NBD114.24) from ONT in R10.4 flow cells. Data was sorted in Nanopore Rapid Analysis and Variant Explorer tool (nano-rave) built recently [15].

### Collection of clinical samples and malaria diagnosis

A total of 1,288 archived blood specimens (DBS and whole-venous blood – VB) from the Centre region of Cameroon were assessed with the DRAG2 multiplex amplicon sequencing assay. These samples were collected between 2022 and 2023 in two high malaria endemic settings including the hyperendemic rural Mfou health district and the mesoendemic urban Yaounde districts. Community-based surveys were conducted in four villages in Mfou HD including Lobe, Nkassomo, Ndangueng, and Mvian to target both febrile and asymptomatic malaria patients. In contrast, hospital-based studies were conducted in five government health facilities in Yaounde including the Odza district hospital (DH), Ahala medicalized Health Centre (MHC), Nkolbisson DH, Etoudi Health Centre (HC), and Cite-Verte DH. Characteristics of the study sites have been described previously [26]. Participation in the study was strictly voluntary with 523 and 765 individuals of all ages enrolled from Mfou HD and Yaoundé HDs, respectively. Approximately 4 ml of whole-venous blood (VB) was collected from each enrolled participant into sterile EDTA tubes and portions used onsite for malaria diagnosis by rapid diagnosis testing (RDT) using SD Bioline RDT kits (SD Standard Diagnostics, Inc.) and microscopy using recommended WHO protocols [27]. Approximately 50µl of the blood specimens were spotted on Whatman 3MM filter papers to constitute dried-blood spots that were stored in airtight plastic bags with desiccant at room temperature. All febrile patients with fever and RDT-positive malaria cases were treated free of charge according to the national guidelines. Malaria parasite quantitation was achieved against 200 leucocytes by microscopy assuming an average leucocyte count of 8000 cells/µl of blood [27].

### *Plasmodium* species detection

Parasite total genetic material (gDNA) was obtained from DBS and VB specimens employing respectively the QIAamp DNA Investigator Kit (Cat.No 56504) and the QIAamp DNA Blood Mini Kit (Cat. No. 51106) and following the manufacturers’ protocols. DNA extracts were quantified in Qubit 4.0 fluorometer (Invitrogen, ThermoFisher Scientific, USA). *Plasmodium* species detection was achieved in a nested-PCR fashion targeting the *Plasmodium 18ssrRNA* homologous gene with species detection specific primers [26, 28]. *Plasmodium* genomic DNA integrity was further assessed in 1*8ssrRNA*-positive samples through genotyping of *pfcsp* genes to validate the parasite gDNA stability and suitability for downstream molecular assays. Quality control measures were achieved using two *P. falciparum* laboratory strains 3D7 and Dd2 and a non-template control (NTC). All non-*falciparum* species found in mono-infection status including *P. ovale* and *P. malariae* mono-infections were excluded from the downstream analyses with DRAG2, while co-infections with *P. falciparum* were kept along with *P. falciparum* mono-infections for DRAG2 amplification and sequencing panels.

### DRAG2 amplicon generation and purification

DRAG2 multiplex PCR amplifications were undertaken on 241 *P. falciparum* confirmed clinical samples including 110 DBS and 131 VB samples in addition to controls (synthetic target specific plasmid, specific *P. falciparum* laboratory strains 3D7 and Dd2, and template-free controls). Using freshly prepared, non-degraded gDNA is recommended to ensure optimal detection accuracy with the DRAG2 multiplex panel. DRAG2A and DRAG2B were carried out simultaneously as described previously with few modifications [15]. All primer sequences were designed with no modification from the initial protocol. Briefly, a 25µl master mix solution was prepared with 5X KAPA HiFi buffer (Roche, Ref 07958846001), 10mM dNTP mix, 10mM of each *pfkelch13, pf18S, pfcrt-c, pfdhfr,* and *pfmdr1-n* primers, 1 µl of KAPA HiFi polymerase enzyme (Roche, Ref 07958846001), nuclease-free water and 10ng/ulgDNA template. Simultaneously, a 25 µl master mix solution was prepared for DRAG2B using 5X KAPA HiFi buffer (Roche, Ref 07958846001), 10mM dNTP mix, 10mM of each *pfcsp, pfmsp2, pfmdr1-c, pfdhps* and *pfcrt-n* primers, 1 µl KAPA HiFi polymerase enzyme (Roche, Ref 07958846001), nuclease-free water and 10ng/ul gDNA template. DRAG2A and DRAG2B were undertaken under similar amplification conditions in a Mastercycler X40 gradient thermocycler (Eppendorf) including a 3mins initial denaturation at 95°C, followed by 40 cycles of 20s denaturation at 98°C, 15s annealing at 60°C and 1 min extension at 72°C, and a 5min final extension at 72°C. The resulting amplicons were visualized on a 1.5% agarose gel alongside a 1kb DNA ladder. Each sample DRAG2A and DRAG2B amplicon sets were pooled together in a 1.5ml Eppendorf lobing tube and purified with 1.8x Agencourt AMPure XP beads (Beckman coulter, USA) as described previously [26], followed by a quantification step using a 1X dsDNA HS Assay Kit in Qubit 4.0 fluorometer (Invitrogen, ThermoFisher Scientific, USA).

### DRAG2 multiplexed Nanopore amplicon sequencing

DRAG2 amplicon pools were sequenced in a multiplexed sequencing fashion in MinION MK1B device using the latest version of the ligation sequencing amplicons Native Barcoding Kit 24V14 (SQK-NBD114.24) from Oxford Nanopore Technologies. Library preparation steps were performed in sets of 24 barcodes according to ONT recommended protocol. Briefly, 200fmol of purified amplicons equivalent to 130ng for a 1Kb DNA length were sequenced for each sample. End-repair and dA-tailing were achieved using the NEBNext® Ultra™ II End Repair/dA-Tailing Module (New England Biolabs, USA) to prepare fragment ends for adapter ligation. End-prepared samples were subsequently quantified using a Qubit 4.0 Fluorometer (Invitrogen, Thermo Fisher Scientific, USA) and subjected to indexing using a unique barcode for each sample. Sample barcoding was performed at equimolar concentrations using the Blunt/TA Ligase Master Mix (New England Biolabs, USA) to ligate T-tailed barcode adapters to dA-tailed DNA fragments, following the Oxford Nanopore Technologies (ONT) V14 protocol. Barcoded samples were further pooled to constitute a pooled barcoded library made of 22 clinical barcodes, positive and negative control barcodes. The pooled library was cleaned using AMPure XP beads (Beckman Coulter) to remove excess adapters and shorter non-specific fragments, then, quantified in Qubit 4.0 fluorometer (Invitrogen, ThermoFisher Scientific, USA). Adapter ligation was then performed using the Quick T4 DNA Ligase (New England Biolabs, USA), a companion module for ONT sequencing from New England Biolabs. A final bead-based cleanup step was performed to purify the ligated library followed by quantification in Qubit 4.0 fluorometer (Invitrogen, ThermoFisher Scientific, USA). A total of 50fmol final library concentration (assuming a 1 kb DNA fragment length in NEBioCalculator - https://nebiocalculator.neb.com/#!/main) was sequenced in MinION MK1B device using the R10.4 flow cell. The run was performed between 8-24 hours on a high-performance, GPU-enabled Dell workstation equipped with an NVIDIA GeForce RTX 4080 Laptop GPU, Intel® Iris® Xe Graphics (128 MB), and a 13th-generation Intel® Core™ i9-13900H processor (2.60 GHz); using the latest version of MinKNOW software for each sequencing set. Basecalling was configured to retain only reads with a minimum Phred quality score of 10 with minimal and maximum read lengths of respectively 20bp and 1.5kb. Real-time basecalling and demultiplexing were performed with MinKNOW with raw data generated in fastq format.

### Bioinformatics analysis

#### Sequence data processing and quality control

Reads were basecalled on-instrument with Dorado using the high-accuracy model (dna_r10.4.1_e8.2_400bps_sup@v5.2.0) for R10.4.1 flow cells [29], and demultiplexed by barcode. Reads were filtered with chopper and all reads with a mean quality score below Q10 or shorter than 150 bp [30] were discarded.

#### Reference construction and read alignment

An amplicon-only reference was built from the target intervals of each DRAG2 panel gene on the *P. falciparum* 3D7 genome. *pfcrt* and *pfmdr1* were each covered by two non-contiguous amplicons spanning the 5’ and 3’ portions of their respective resistance-associated regions (*crt-N/crt-C; mdr1-N/mdr1-C*), while *pfdhfr, pfdhps, pfkelch13, pfmsp1, pfmsp2, pfcsp* and *18ss* rRNA were each covered by a single amplicon. We further aligned filtered reads to this reference with minimap2 using the map-ont preset [31, 32], and sorted and indexed alignments with samtools [33]. For every sample and amplicon, per-base depth and summarized coverage were computed as median and mean depth and the fraction of the target covered at 1x, 10x and 20x, and these profiles were compared against the positive and negative controls included in each sequencing set.

#### Variant calling

Genetic variants from each alignment were called with Clair3 [34] and freebayes [35], with both callsets normalized against the 3D7 genome with bcftools norm [36], and only genotype calls supported by concordant, quality filtered evidence from both callers were retained.

#### Drug resistance genotyping and susceptibility inference

At each established resistance codon in *pfcrt* (K76T), *pfdhfr* (N51I, C59R, S108N, I164L/M), *pfdhps* (S436A/F, A437G, K540E/N, A581G, A613S/T), *pfmdr1* (N86Y, Y184F, S1034C, N1042D, D1246Y) and *pfkelch13,* the genotype from the reconciled callset was extracted and translated into the corresponding amino acid change. For *pfkelch13,* twelve WHO-validated propeller domain markers of artemisinin partial resistance (F446I, N458Y, M476I, Y493H, R539T, I543T, P553L, R561H, P574L, C580Y, R622I, A675V) were screened, excluding A578S, the most common African *Kelch13* variant, which is not associated with delayed parasite clearance. We further combined the *pfdhfr* and *pfdhps* genotypes of each sample into the corresponding haplotype and classified chloroquine, sulfadoxine-pyrimethamine, pyrimethamine, and artemisinin susceptibility from established genotype-phenotype rules.

#### Variant burden and CSP C-terminal diversity

SNPs and INDELs were counted per sample for *msp2* and *csp* from the reconciled callset. For *csp*, we further restricted analysis to the C-terminal domain that overlaps current vaccine constructs, tallying variant frequency by position and classifying each sample as carrying or lacking a non-synonymous change in this region.

#### Species assignment

Sequenced reads were mapped to the full-length reference genomes of *P. falciparum* 3D7 (Pf3D7_01_v3, version 2020-09-01), *P. malariae* (PmUG01_01_v1, version 2020-09-01), *P. vivax* (PvP01_01_v2, version 2020-09-01) and *P. ovale* (LT594505, version 2018-06-15) with minimap2 (Li, 2018, 2021). Mapped read pileups were inspected with the Integrative Genomics Viewer [37] while BAM files were sorted with samtools [36]. bam-readcount was used to calculate read counts at each diagnostic position [38] and summary plots produced with pandas, seaborn, and matplotlib.

#### DRAG2 genotyping and comparative analysis with regional datasets

Marker calls for the DRAG2 cohort were read from the aligned reads rather than from the variant call files. Each codon was recovered between two anchor bases placed six reference positions either side of it, and a read counted only when the span between the anchors matched the reference length, so that a multi-base change such as the *pfcrt* CVIET haplotype was read correctly. Only primary alignments with mapping quality of at least 20 were used. A codon was evaluable when at least 100 reads spanned it in full, and a residue was called present when carried by at least 100 reads and by at least 10% of the codon depth. Samples below the threshold left the denominator rather than counting as wild type, since keeping shallow wild-type calls while discarding shallow mutant calls biases prevalence downwards.

Samples carrying two residues were counted as carriers. The codons of *pfcrt* 72 to 76 and of *pfmdr1* 86 and 184 were also read as read-level haplotypes, from the same read, so that CVIET was observed rather than inferred. Reference genotypes came from the MalariaGEN Pf8 release (https://www.malariagen.net/resource/36/), restricted to the 14,508 African samples passing quality control. Pf8 is Illumina whole-genome data at a few tens of reads per position, so the 100-read threshold cannot apply to it and its released calls were used as published. Carriers and non-carriers in two groups were compared with Fisher’s exact test, preferred to a normal-approximation test of two proportions because several markers are fixed at 0% or 100% or rest on few carriers. Differences in prevalence carry Newcombe 95% confidence intervals, individual prevalences Wilson intervals. Bonferroni correction was applied within each pairwise comparison and over the informative markers only, since a marker with no carrier in either group returns p = 1 by construction; for DRAG2 against Pf8 Cameroon this gave 21 tests and a threshold of 0.0024. For *csp* and *msp2*, each sample was reduced to one majority sequence and nucleotide diversity was computed per site over the positions callable in at least 50% of DRAG2 samples, the same positions for every group, then reported per protein domain. Analyses used Python 3.10 with samtools 1.23 and bcftools 1.23.1. The code is available at https://github.com/KhadimGueyeKGY/drag2_camgen_2025.

#### Statistical analysis

Parasitemia and coverage were summarized by sample type and site as the median with the 2.5th and 97.5th percentiles of the observed distribution and drug resistance marker frequencies were reported as exact proportions stratified by site and sample type.

#### Ethics approval

Ethical approval was obtained from the Regional Research Ethics Committee of the Centre region of Cameroon with the registration number CE-No092700/CRERSHCe/2022, while administrative authorizations were obtained from local authorities in the Centre region of Cameroon. Participation in the study was strictly voluntary, and all participants provided written informed consent.

## Results

### Malaria distribution across study sites

The study enrolled 1288 participants including 765 from health districts in urban Yaounde and 523 from rural communities in Mfou HD. Females dominated in the study population accounting for 60.78% (465/765) in Yaounde HDs and 58.70% (307/523) in Mfou HD with no significant differences across the sites (Table 1). Age distribution patterns varied significantly between urban and rural sites (p<0.0001). Less than five years old children dominated the study population in urban Yaounde HD where investigations were conducted at the health facilities, accounting for 31.63% of overall population in these sites. This group was less vulnerable to malaria infections in the rural communities of Mfou HD where there was a homogeneous distribution of age groups across the study villages with no significant variations. Urban populations were more febrile, with an average temperature of 37.70׈±׈1.11׈°C and a fever prevalence of 13.07% (100/765). In contrast, community based surveys in rural Mfou HDs showed a much lower fever prevalence (4.17%), indicating mostly asymptomatic individuals. These rural participants were less symptomatic as they were recruited during household based community surveys, where people are met in their normal daily conditions. This differs from hospital based surveys where individuals usually seek care only when they are febrile, leading to higher fever rates in urban HDs. Despite being more febrile to malaria infections, urban populations of Yaounde HDs exhibited lower levels of hemoglobin with an average anemia rate of 14.25% (109/765). Anemia prevalence was significantly higher among participants enrolled in rural Mfou villages (21.99%, 115/523) than in urban Yaounde HDs (14.25%, 109/765) (p<0.0001). The data highlight the value of community and household׈based surveys for identifying non׈febrile individuals who may still be vulnerable to malaria infection.

**Table 1:** Baseline characteristics of study population in Yaounde and Mfou health districts.

| **Parameters** |  | **Study sites** |  | **p-values** |
|  |  | Urban Yaounde N=765 (n(%)/Mean±SD) | Rural Mfou<br>N=523 (n(%)/Mean±SD) |  |
|---|---|---|---|---|
| Sex | Male | 300 (39.22) | 216 (41.30) | 0.4533<sup>**</sup> |
|  | Female | 465 (60.78) | 307 (58.70) |  |
| Age | < 5 | 242 (31.63) | 51(9.75) | **<0.0001**<sup>\*</sup> |
|  | 5-9 | 91 (11.90) | 75 (14.34) | 0.2185<sup>*</sup> |
|  | 10-14 | 78 (10.20) | 86 (16.44) | **0.0012**<sup>\*</sup> |
|  | 15-24 | 164 (21.44) | 66 (12.62) | **<0.0001**<sup>\*</sup> <0.0001<sup>\*\*</sup> |
|  | 25-49 | 128 (16.73) | 110 (21.03) | 0.0538<sup>*</sup> |
|  | > 50 | 62 (8.10) | 135(25.81) | **<0.0001**<sup>\*</sup> |
| Temperature (<sup>o</sup>C) |  | 37.70±1.11 | 36.717 ± 0.81 | **<0.0001**<sup>\*\*</sup> |
| Fever |  | 100(13.07) | 21 (4.02) | **<0.0001**<sup>\*\*</sup> |
| Haemoglobin (g/dl) |  | 11.48±1.86 | 12.773 ± 1.91 | **<0.0001**<sup>\*\*</sup> |
| Anaemia |  | 109(14.25) | 115(21.99) | **<0.0001**<sup>\*\*</sup> |
| 18ssrRNA PCR |  | 145(18.95) | 181(34.61) | **<0.0001**<sup>\*\*</sup> |
| Sub-microscopy |  | 4(0.005) | 8(1.53) | 0.0790<sup>**</sup> |
| *P. falciparum* |  | 169(22.09) | 187(35.76) | **<0.0001**<sup>\*\*</sup> |
| *P. ovale* |  | 9(1.18) | 7 (1.34) | 0.0790<sup>**</sup> |
| *P. malariae* |  | 10(1.31) | 16 (3.06) | 0.0281<sup>**</sup> |
| Mixed *P.f* infections |  | 10(1.31) | 10(1.91) | 0.3886<sup>**</sup> |
| Parasitemia (p/ul) | <1000 | 53 (32.32) | 134 (69.07) | **<0.0001**<sup>\*\*</sup> |
|  | 1000-10000 | 44 (26.83) | 57 (29.38) | 0.677<sup>**</sup> |
|  | >10000 | 67 (40.85) | 3 (1.54) | **<0.0001**<sup>\*\*</sup> |

\*Variation within age groups between health districts; \*\*variation across health districts; Values in bold denote statistically significant differences between groups or health districts; <sup>o</sup>C, degree Celsius; g/dl, gram per deciliter of blood.

Despite harbouring the most febrile populations, the urban Yaounde HDs exhibited a lower malaria PCR-confirmed prevalence of 18.95% (145/765) compared to 34.61% (181/523) prevalence recorded among the asymptomatic populations of Mfou HD. Submicroscopic cases were rare among the study populations in both study sites with malaria infections caused by *P. falciparum* (22.09%), *P.malariae* (1.31%) and *P. ovale* (1.18%) in urban Yaounde; while *P. falciparum* (35.76%), *P.ovale* (1.34%) and *P. malariae* (3.06%) were responsible for all malaria cases found in Mfou HDs primarily in monoinfection status (Table 1). Non-falciparum infections were mainly found in co-infections with *P. falciparum*. Variations in malaria clinical symptoms have led to important differences in parasitemia levels between the two study sites. Urban Yaounde HDs sites harbor a higher proportion of high-density infections, whereas rural Mfou HDs were characterized by predominantly low-density reflecting the high proportions of asymptomatic infections in these communities (Table 1). In urban Yaoundé health districts, parasite densities ranged from 46–272800 parasites/µL with an average of 28112 parasites/µL, whereas in rural Mfou villages they ranged from 30–135200 parasites/µL with an average of 2547parasites/µL. Low parasitemia (<1,000 parasites/µL) was substantially more common in rural Mfou HD (69.07%) than in urban Yaounde HDs (32.32%), consistent with the predominance of asymptomatic infections in the rural localities of Mfou HD. Moderate parasitemia (1,000–10,000 parasites/µL) occurred at similar frequencies in both sites with no significant difference (p=0.677). In contrast, high parasitemia (>10,000 parasites/µL) was strikingly more frequent in urban Yaoundé HDs (40.85%) compared to Mfou HD (1.54%).

All 326 malaria cases were submitted to DRAG2 multiplex amplifications and 241 P*. falciparum* infections including 110 DBS and 131 venous blood samples were successfully validated and advanced to DRAG2 ONT amplicon sequencing to assess its applicability to clinical malaria samples and to screen drug׈resistance mutations and vaccine׈target genetic diversity. The remaining 85 samples failed sequencing criteria due to insufficient parasite gDNA (<10׈ng/µL), a limitation strongly associated with the high proportion of low׈density infections, particularly in Mfou, where 69.07% of participants had parasitemia <1,000׈parasites/µL and 4.56% had extremely low counts (0-40׈parasites/µL) in DBS with no availability of corresponding VB specimens. Additional exclusion reasons included poor sample quality with limited DBS or VB samples, low gDNA integrity with absence of few DRAG2 targeted marker amplification, and library preparation failures resulting from inadequate input for end׈prep (<200׈fmol).

### DRAG2 ONT multiplex sequencing throughput and read quality

A total of 241 clinical samples were successfully sequenced in eleven DRAG2 multiplexed ONT sequencing runs (Table 2). The sequencing runs lasted 12-24 hours for DBS samples and 12-21 hours for VB samples, depending on the targeted throughput for quality passed reads and bases. The overall sequencing throughput per run (24 barcodes of 22 clinical samples, positive and no-template negative controls) ranged 40.3-74.3GB for DBS and 46-93.5GB for VB, corresponding to respectively 4.27-9.01 and 4.2-7.63 million reads generated. DRAG2 multiplexed sequencing performed well for both sample types, with average 85.96% and 72.93% of reads and bases passing the minimum Q10 quality score for DBS samples, compared to 79.04% and 63.39% of passed reads and bases for VB samples. The average read Phred quality score (Q-score) was high across the sample types with a median Q-score ranging Q17-19 across all sequencing sets, with all falling within ONT specification for R10.4.1 flow cells. Read length varied across sample types with an average N50 of 636.4 (627-689) for DBS samples and 733.83 (652-759) for VB samples. From our DRAG2 sequencing expectations, these higher N50 from both sample types indicate intact long amplicons and contribute to improved detection accuracy across targeted loci. These data further support the read distribution of targeted *P. falciparum* markers in the DRAG2A (459-868bp) and DRAG2B (494-975bp) multiplexed amplicons, with sufficient data generated in real and short period of time to monitor drug resistance and vaccine variants among *P. falciparum* species circulating in Centre Cameroon region.

**Table 2:** DRAG2 multiplexed ONT sequencing runs and throughputs in clinical *P. falciparum* isolates from the Centre Cameroon region.

| ONT run name | Sample type | Samples per run | Run time | Data produced (GB) | Estimated bases (GB) | Reads generated (M) | Reads called (M) | Pass bases (GB) | Pass bases (%) | Pass reads (%) | N50(bp) | Median Q-score |
|---|---|---|---|---|---|---|---|---|---|---|---|---|
| A | DBS | 22 | 22h33min | 50.4 | 6.73 | 9.01 | 8.06 | 5.55 | 82.47 | 89.46 | 633 | 17.5 |
| B | DBS | 22 | 12h0min | 43.9 | 3.50 | 4.56 | 3.88 | 2.77 | 79.14 | 85.09 | 627 | 18.3 |
| .C | DBS | 22 | 12h0min | 40.3 | 3.22 | 4.27 | 3.74 | 2.54 | 78.88 | 87.59 | 620 | 19.0 |
| D | DBS | 22 | 24h0min | 43.3 | 3.41 | 4.07 | 3.24 | 1.91 | 56.01 | 79.61 | 613 | 17.8 |
| E | DBS | 22 | 22h53min | 74.3 | 5.93 | 7.19 | 6.33 | 4.04 | 68.13 | 88.04 | 689 | 18.4 |
| J | VB | 22 | 12h0min | 46 | 3.69 | 4.2 | 3.73 | 2.53 | 68.56 | 88.81 | 652 | 17.2 |
| K | VB | 22 | 12h0min | 38.9 | 3.09 | 4.41 | 2.75 | 1.95 | 63.11 | 62.36 | 757 | 18.3 |
| L | VB | 22 | 18h36min | 57.6 | 4.64 | 5.22 | 4.26 | 2.88 | 62.07 | 81.61 | 759 | 17.6 |
| M | VB | 22 | 21h13min | 93.5 | 7.4 | 7.63 | 6.05 | 4.39 | 59.32 | 79.29 | 768 | 17.3 |
| N | VB | 22 | 14h50min | 63.6 | 4.39 | 5.08 | 4.39 | 3.03 | 69.02 | 86.42 | 751 | 18.8 |
| O | VB | 22 | 20h29min | 61.6 | 4.77 | 5.81 | 4.4 | 2.78 | 58.28 | 75.73 | 716 | 17.1 |

Letters denote ONT sequencing runs on dried blood spot (DBS) samples (run A, B, C, D, E) and whole venous blood (VB) samples (J, K, L, M, N, O). A run is a set of 24 barcodes comprising 22 clinical samples, a *pf3D7* positive control and a no-template negative control. GB: giga base; M: millions of reads; bp: base pairs; Q-score: Phred quality score. N50: the read length above which 50% of bases occur in reads of at least that size. Sequencing time is expressed in hours and minutes.

### DRAG2 amplicon coverage profile across clinical samples

The DRAG2 sequencing performance was assessed using median amplicon coverage of clinical isolates mapped to the *P. falciparum* 3D7 reference genome, and by comparing clinical field samples with assay controls (Figure 1). Positive pf3D7 control samples yielded high and consistent coverage across the panel with higher median depths across all the drug resistance loci, including *crt-n* (4432.891, 14-9.5-45443.5), *crt-c* (7119.707, 5-76490.5), *dhfr* (13270.0 , 88071.75), *mdr1-n* (7665.371, 7.5-54982.25), *mdr1-c* (3860.23, 3-49265), *dhps* (835.7738,0-7427 ) and *kelch13* (6825.384, 8-61536.75), the vaccine loci *csp* (1504.508, 3-10090.25) and *msp2* (1960.946,1.5-25005.5 ), and the species detection 18s loci (264.437, 0.3-3966.6). This confirms robust amplification and sequencing across the entire DRAG2 panel. In contrast, negative control samples revealed minimal coverage across all targets, indicating no off-target amplification and validating assay specificity. Clinical field samples displayed different coverage profiles reflecting expected variability in parasite density and sample quality. Higher coverage indexes were found for drug-resistance amplicons that exhibited a coverage range of 3860X-13270X, except the dhps loci that revealed a <1000x average coverage. Vaccine target amplicon coverage was moderate ranging from 1504X-1960X in *pfcsp* and *pfmsp2*. The coverage was quite low for the 18s species detection target, with a median coverage of 8.05 values in clinical *P. falciparum* isolates. This reduced coverage is likely reflecting the variation in parasite densities and the technical difficulties in amplifying highly polymorphic regions such as vaccine (*msp2* and *csp*) and species detection targets (18s).

**Figure 1:**
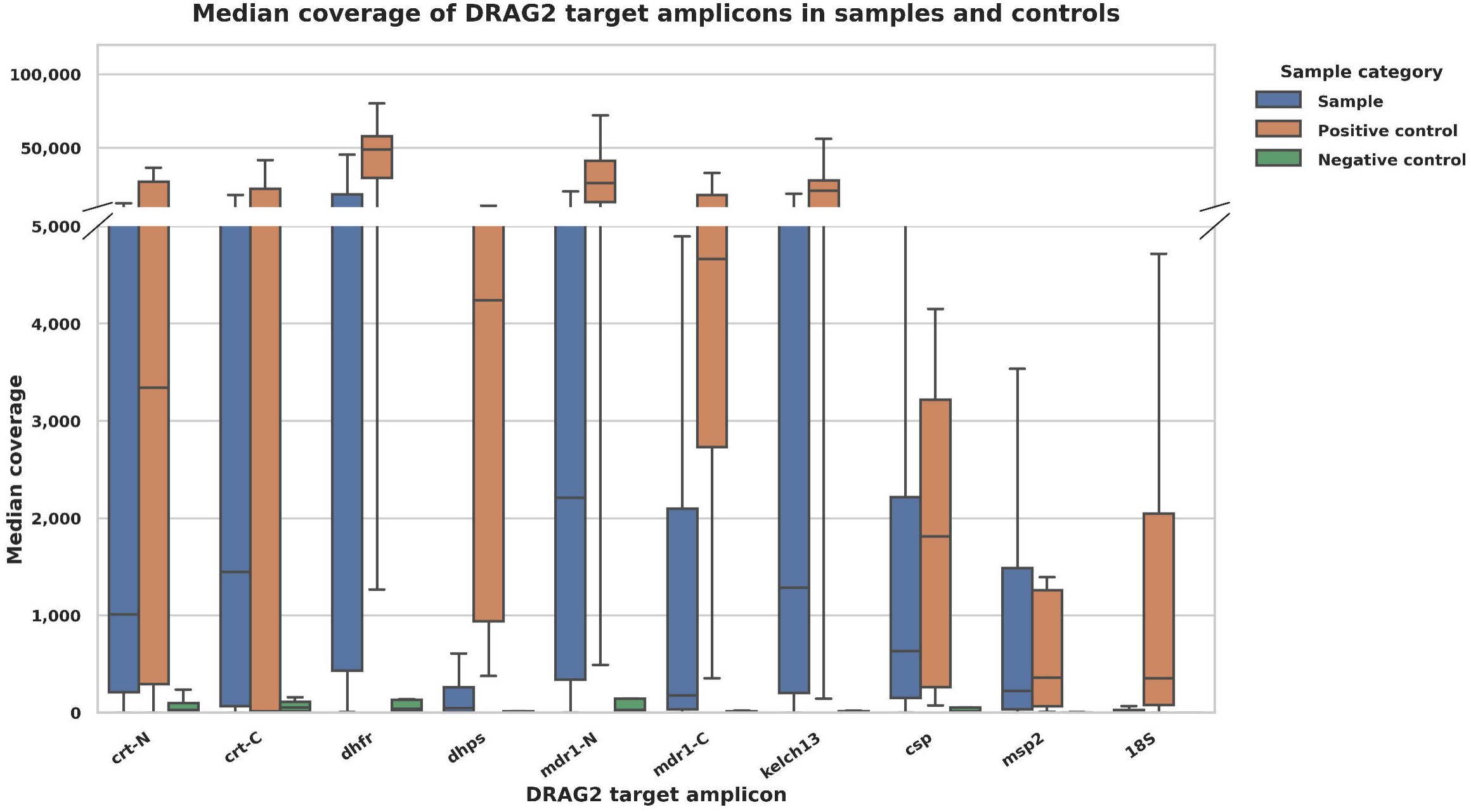
Coverage distribution of DRAG2 amplicons across clinical *P. falciparum* isolates and control samples.

*P. falciparum* parasitemia varied across the study sites because of variations among patients’ clinical status in both sites, with mainly asymptomatic patients in Mfou HD communities and febrile populations in Yaounde HDs. The median parasitemia was 1451p/µl (95% CI: 350.9-7,508.45; range 164-8024 p/µl) and 477.5 p/µl (95% CI: 8.25-16640; range 0-135200 p/µl) respectively in DBS and VB samples from Mfou HD. The parasitemia was significantly higher among febrile patients in Yaounde HDs with a 10365 p/µl (95% CI: 85.6-173,913.3; range of 62-255,418) median rate. The DRAG2 minimal parasitemia cut-off to achieve significant coverage and accurate variants calling along the pf3D7 reference chromosome was assessed through sample stratification by parasitemia ranges including 0-40, 40-100, 100-200, 200-500, 500-1000, 1000-5000, >5000 parasites per 200 WBCs in respect to initial DRAG2 published protocol. The coverage profiles varied across the sample types in accordance with differences observed in parasitemia rates in DBS and VB samples. Reads coverage to pf3D7 reference chromosome was very low and close in DBS samples with parasitemia range of 0-40 p/ul. This revealed that parasite sequences generated from DBS samples and having less than forty parasites per 200 WBCs were unlikely to meet the minimal coverage score for validation and accurate calling of *P. falciparum* clinical variants across the reference chromosome. This is likely due to the low parasite materials found in very low parasite densities among clinical *Plasmodiu*m parasites as observed in asymptomatic patients in Mfou HD. Coverage profiles of clinical *P. falciparum* isolates remained high for VB samples across all parasitemia groups, with higher coverage profiles achieved for samples with higher parasitemia (Figure 2). DRAG2 can therefore capture the full spectrum of clinical malaria infections from low density to high density cases, a situation which is highly suitable for malaria genomic surveillance in endemic areas. The results support the applicability of DRAG2 multiplexed amplicon sequencing assay across all parasitemia groups for VB samples and indicate a minimum parasitemia threshold of 40 parasites per 200 WBCs for clinical DBS samples. This further sets a clear operational threshold for sample quality and DBS suitability for genomic analyses, especially in areas where the *Plasmodium* parasitemia varies widely across patients.

**Figure 2:**
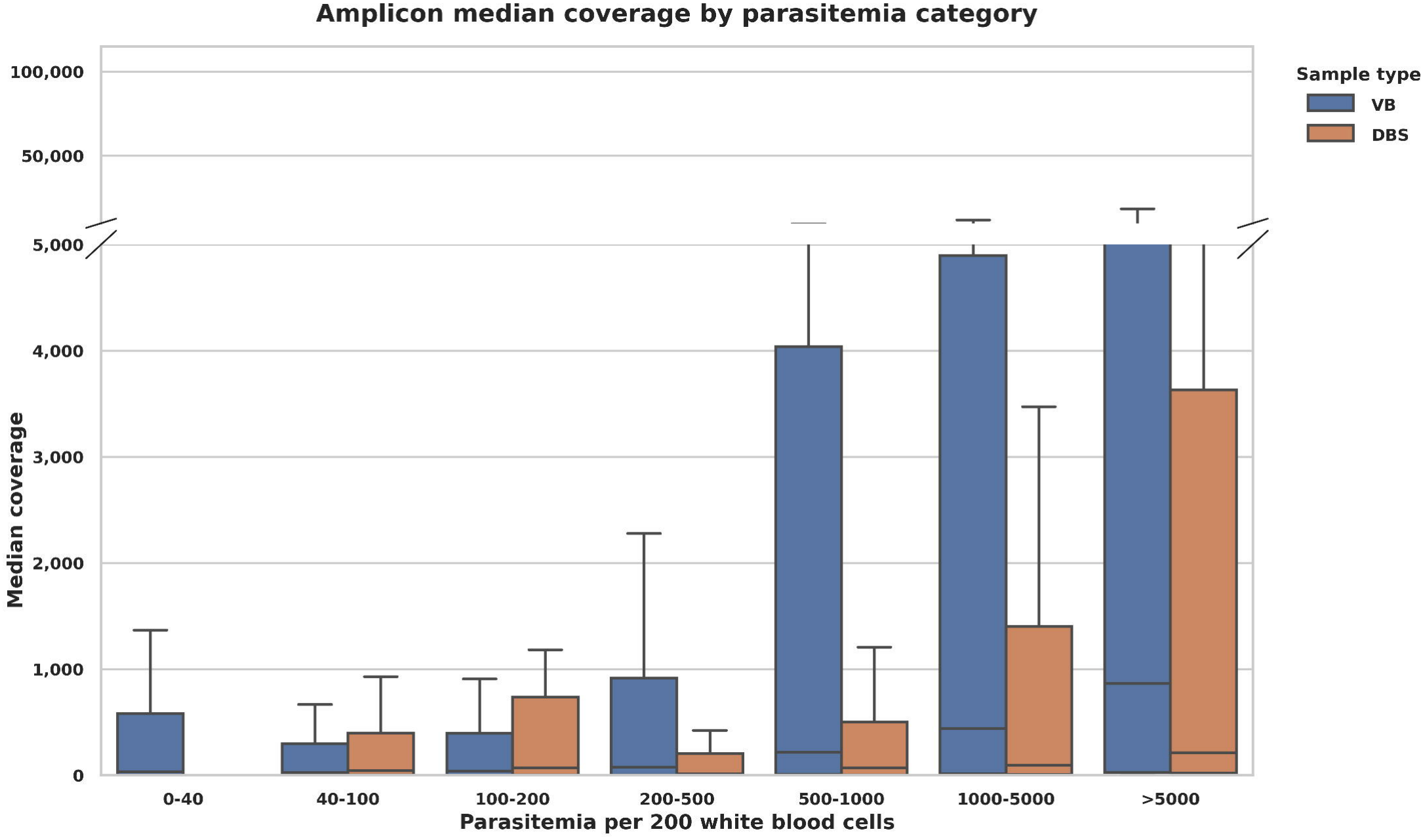
Coverage distribution of DRAG2 amplicons across clinical sample types.

The DRAG2 assay successfully detected all targeted *P. falciparum* molecular markers in both DBS and VB samples across various sequencing runs, confirming that its applicability is independent of sample type and sequencing run (Figure 3). However, sequencing depth varied between sample types, with venous blood generally yielding higher median amplicon coverage than DBS. For DBS samples, median coverage depths were 276x (*crt c* ), 378.5x (*crt n*), 3621.5x (*mdr1 n*), 63.75x (*mdr1 c*), 358x (*kelch13*), 66.5x (*dhps*), 7147.25x (*dhfr*), 215x (*csp*), and 141x (*msp2*), whereas VB samples showed deeper coverage at 5439x, 2344.5x, 1164x, 321x, 2607x, 190x, 1803x, 1314x, and 362x respectively for the same amplicons. *Dhps* constituted a low performing amplicon in both sample types, with VB providing more reliable and slightly deeper coverage than DBS. Hence, *dhps* genotyping within the DRAG2 panel may link to insufficient sequencing depth for high quality genotyping in poor quality samples. *Dhps* profiles in both sample types showed that this target may range among the main sensitive amplicons for the DRAG2 multiplexed amplicon-sequencing panel and should gain careful interest during analyses. Moreover, the species detection 18s marker exhibited similar low coverage patterns in both DBS and VB and may constitute an additional sensitive marker for the DRAG2 panel. The overall results indicate that while both DBS and VB are suitable for DRAG2 amplicon sequencing, coverage depth is amplicon dependent, and VB consistently exhibited stronger performance for all drug resistance and vaccine target loci.

**Figure 3.**
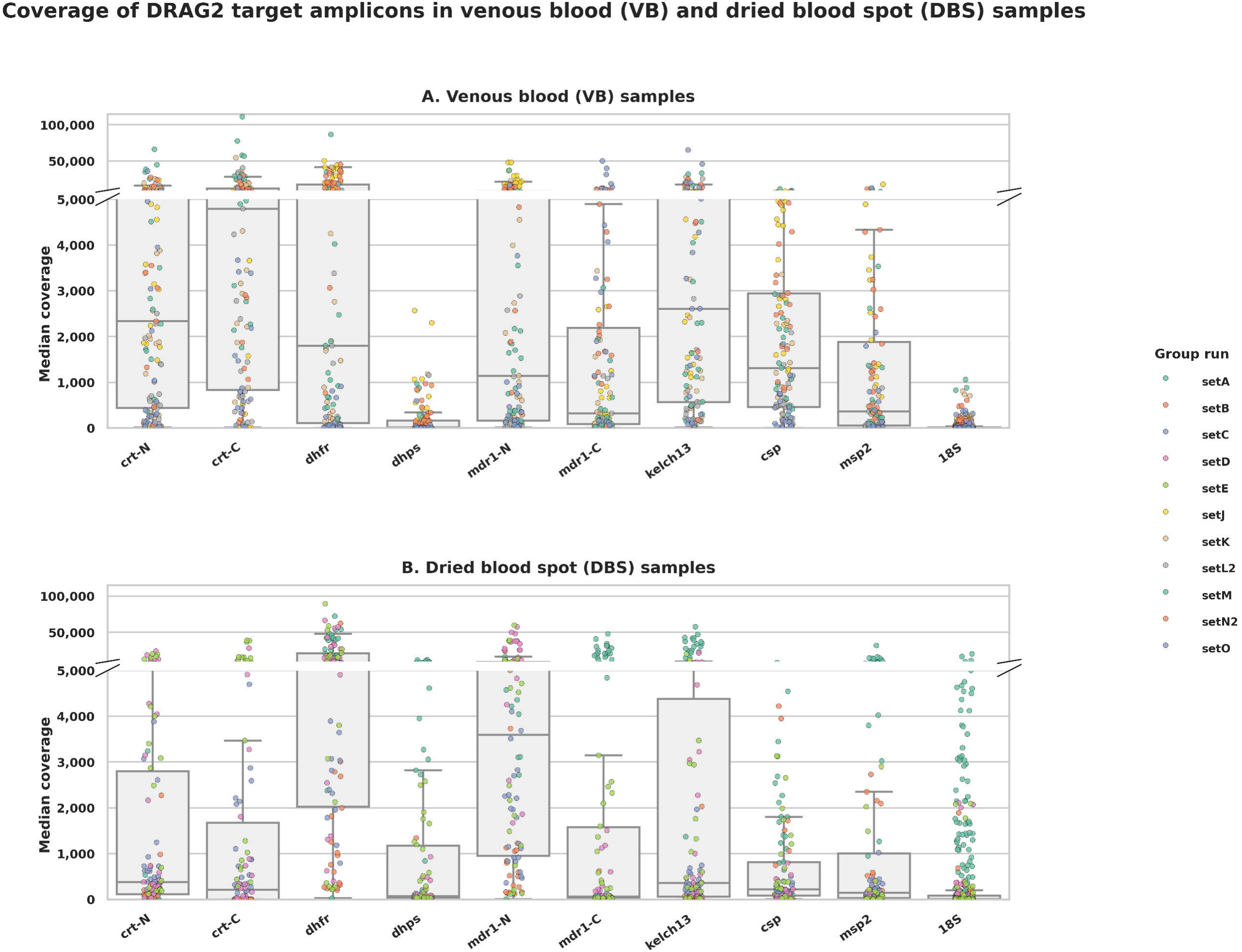
Coverage distribution profiles of DRAG2 amplicons across *P. falciparum* molecular targets in venous blood and dried blood spot samples. Coverage profiles are shown for each targeted amplicon. Panel A represents venous blood samples, and Panel B represents DBS samples. The y axis indicates the median number of reads covering each targeted amplicon per clinical sample across the MinION sequencing runs.

### Anti-malarial drug resistance frequencies in clinical *P. falciparum* isolates

All 241 successfully sequenced DRAG2 amplicon pools passed the Nano-Rave built in pipeline, confirming reliable detection of targeted SNPs associated with resistance to reference antimalarials, vaccine and species detection diversity. A total of 13 non-synonymous mutations associated with antimalarial resistance were detected across the study population from the two study sites in the Centre region of Cameroon (Table 3). The missense mutations found were functional substitutions in *pfcrt* (K76T); *pfdhfr* (C59R, N51I, S108N, I164L); *pfdhps* (A437G, S436A, S436F); and *pfmdr1* (N86Y, Y184F, S1034C, N1042D, and D1246Y). Few differences were found in mutation prevalences between DBS and VB samples across the two study sites, with marked geographic variations in mutation distribution profiles. High-level distribution of pyrimethamine and sulfadoxine associated-resistance markers was found across the study populations with comparable prevalence between the two study sites. For pyrimethamine resistance, *pfdhfr* mutation C59R was detected at very high frequencies in both Yaoundé and Mfou and were found almost fixed in DBS samples from urban Yaounde HDs (100%, 88/88) and rural Mfou HD (95.5%, 21/22). A comparable frequency of this mutation was also found in VB samples from Mfou HDs (84.7%, 111/131). Similarly, the S108N substitution, another key mutation associated to pyrimethamine resistance was frequently found at both study sites, with a 100% (88/88) prevalence in DBS samples from urban Yaounde HDs, and a 95.5% (21/22) and 94.7% (124/131) prevalence respectively in DBS and VB samples from rural Mfou HD. The *pfdhfr* I164L mutation which also mediates resistance to pyrimethamine was found at very low frequency in urban Yaounde HDs (3.4%, 3/88) and was completely absent in rural Mfou HD. The N51I mutation distribution was moderate in DBS samples from urban Yaounde HDs (65.9%, 58/88) and low in DBS (31.8%, 7/22) and VB (31.3%, 41/131) from rural Mfou HD. As for sulfadoxine resistance, similar distribution patterns were found in the distribution of *pfdhps* associated mutations in both study sites. The A437G substitution constituted the predominant mutation mediating resistance to sulfadoxine with a prevalence of 61.4% (54/88) and 63.6% (14/22) in DBS samples respectively from Yaounde HDs and Mfou HD. Two additional mutations were found to be associated with sulfadoxine resistance at low frequencies, including the S436A and S436F mutations whose frequencies are shown in Table 3. Mutations in *pfmdr1*, associated with reduced susceptibility to amodiaquine, mefloquine, lumefantrine, and partial artemisinin, also showed site-specific distribution. The Y184F substitution constituted the primary mutation driving resistance to these drugs in both study sites at various frequencies. Its prevalence extended from 58% (76/131) in VB samples from Mfou HD to 76.1% (67/88) in DBS samples from urban Yaounde HDs. Additional key mutations driving the resistance to these antimalarials included the D1246Y (0.8-12.5%) and N86Y (3.1-9.1%) found in urban Yaounde HDs and rural Mfou HDs, as well N1042D (12.5%, 11/88) and S1034C (12.5%, 11/88) that were only detected in clinical *P. falciparum* isolates circulating in Yaounde HDs, with no frequencies in the rural communities of Mfou HD. The *pfcrt* K76T mutation which is associated with chloroquine resistance occurred at low frequencies of 2.27% (2/88) in DBS samples from urban Yaounde HDs and 6.87% (9/131) in VB samples from rural Mfou HD communities. No mutation in the *pfkelch13* gene associated with artemisinin resistance was detected at either study site, indicating the absence of established molecular signatures of artemisinin resistance in the study health facilities of the Centre Region of Cameroon. Two evaluable DRAG2 samples carried a non-synonymous *pfkelch13* change, V589I, which is on neither the WHO validated nor the candidate list (Table 3).

**Table 3:**
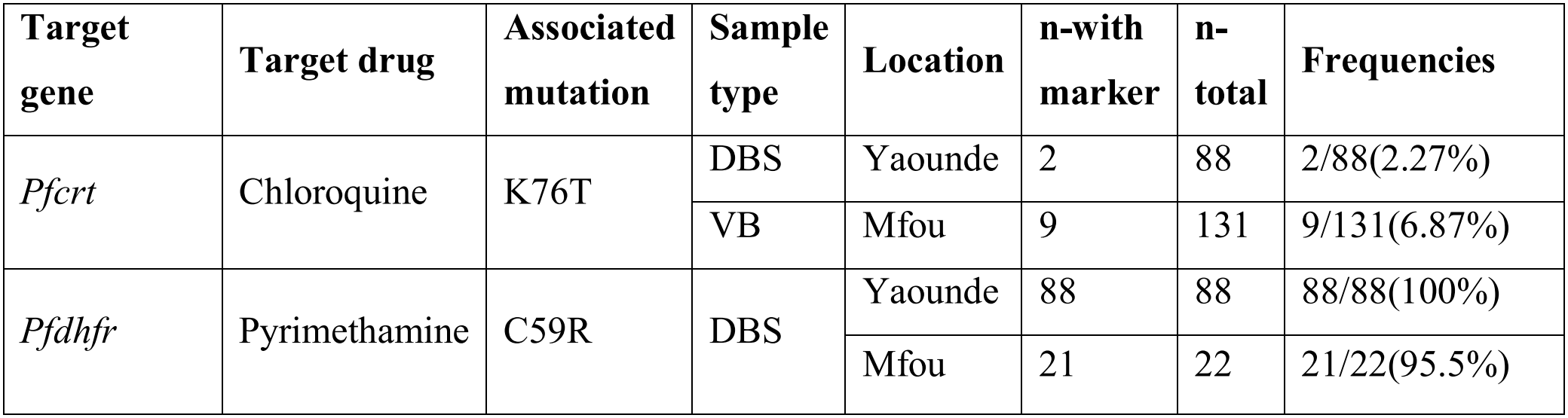
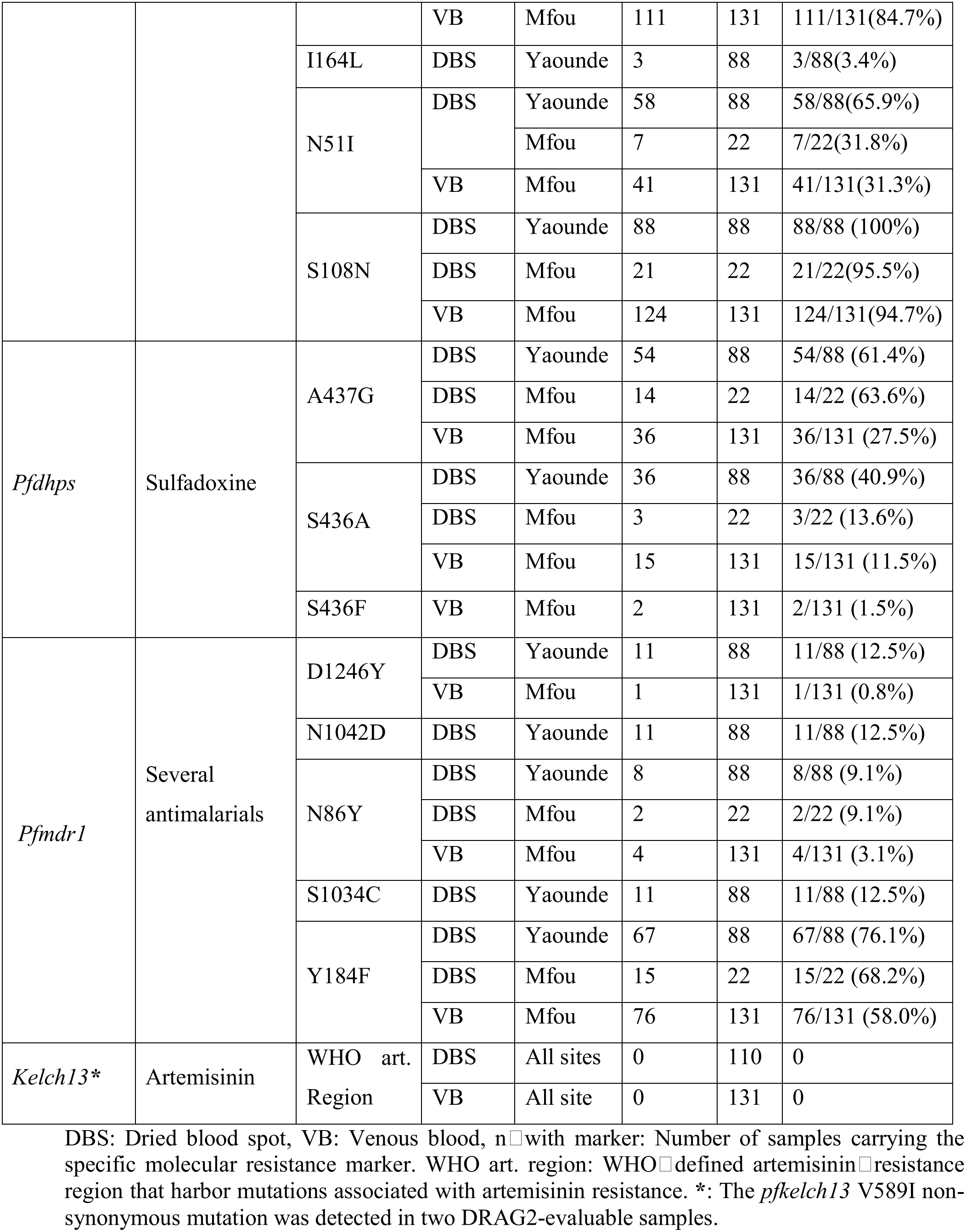
Distribution of *P. falciparum* targeted drug resistance markers across sample types in urban Yaounde HDs and rural Mfou HD in Centre Cameroon region.

### Haplotype diversity and inferred antimalarial resistance

Haplotype distribution among *pfdhfr* and *pfdhps* revealed similar patterns between urban and rural settings. The predominant *pfdhfr* haplotype in the study sites was the quadruple mutant IRNI, detected in 47% (52/110) of samples from urban Yaounde HD and 32% (42/131) from rural Mfou, HD. Only 2% (2/110) and 9% (12/131) of samples respectively from both sites carried the wild type NCSI genotype. For *pfdhps*, the well established sulfadoxine resistance SGKAA haplotype (S436, G437, K540, A581, and A613) was present in both study sites, with a higher prevalence in Yaoundé (46%) than in Mfou (36%) (Table 4).

**Table 4:** *Pfdhfr* and *pfdhps* haplotypes and inferred antimalarial resistance frequencies in clinical *P. falciparum* isolates in the Centre Cameroon region.

| **Target gene** | **Haplotype name** | **Location** | **N(frequency)** | **Antimalarial susceptibility status in clinical *P. falciparum isolates*** |  |  |  |  |  |  |  |  |  |  |  |
|  |  |  |  | **CQ** |  | **SX** |  | **PYR** |  | **PY-RX** |  | **SP-IPTp** |  | **ART** |  |
|  |  |  |  | R | S | R | S | R | S | R | S | R | S | R | S |
|---|---|---|---|---|---|---|---|---|---|---|---|---|---|---|---|
| Dhfr | IRNI | Yaounde | 52/110(47.3%) | 0 | 52 | 0 | 52 | 52 | 0 | 52 | 0 | 42 | 10 | 0 | 52 |
|  |  | Mfou | 42/131(32.1%) | 1 | 41 | 0 | 42 | 42 | 0 | 42 | 0 | 13 | 29 | 0 | 42 |
|  | NCSI | Yaounde | 2/110 (1.82%) | 0 | 2 | 0 | 2 | 0 | 2 | 0 | 2 | 0 | 2 | 0 | 2 |
|  |  | Mfou | 12/131(9.16%) | 1 | 11 | 0 | 12 | 0 | 12 | 0 | 12 | 0 | 12 | 0 | 12 |
|  | Other | Yaounde | 34/110 (30.91%) | 0 | 34 | 0 | 34 | 34 | 0 | 34 | 0 | 0 | 34 | 0 | 34 |
|  |  | Mfou | 99/131(75.57%) | 0 | 99 | 0 | 99 | 99 | 0 | 99 | 0 | 0 | 99 | 0 | 99 |
| dhps | SGKAA | Yaounde | 51/110(46.36%) | 0 | 51 | 0 | 51 | 51 | 0 | 51 | 0 | 42 | 9 | 0 | 51 |
|  |  | Mfou | 48/131(36.64%) | 0 | 48 | 0 | 48 | 48 | 0 | 48 | 0 | 13 | 35 | 0 | 48 |
|  | Other | Yaounde | 37/110(33.63%) | 0 | 37 | 0 | 37 | 35 | 2 | 35 | 2 | 0 | 37 | 0 | 37 |
|  |  | Mfou | 105/131(80.15%) | 1 | 104 | 0 | 105 | 93 | 12 | 93 | 12 | 0 | 105 | 0 | 105 |

CQ: chloroquine, SX: sulfadoxine, PYR: pyrimethamine, SP.RX: combination sulfadoxine-pyrimethamine (SP) as treatment for symptomatic malaria, SP.IPTp: combination SP for intermittent preventive therapy in pregnancy, ART: Artemisinin, R: resistance, S: susceptible.

Inference of anti-malarial drug susceptibility and resistance profiles based upon SNPs genotypes revealed a high resistance prevalence to pyrimethamine and sulfadoxine, reflecting the high distribution of *pfdhfr* and *pfdhps* mutations in the study sites. In contrast, chloroquine, sulfadoxine, and Artemisinin showed a full susceptibility profile with no detected *Kelch13* mutation across both study sites in the Centre region of Cameroon (Figure 4). Inferred susceptibility to sulfadoxine for intermittent treatment of malaria in pregnancy (IPTp) was common across the study populations, with susceptible haplotypes predominating over resistant haplotypes. This further supports the need for continue monitoring of resistant profiles to inform decisions on the continued use of this antimalarial intervention.

**Figure 4:**
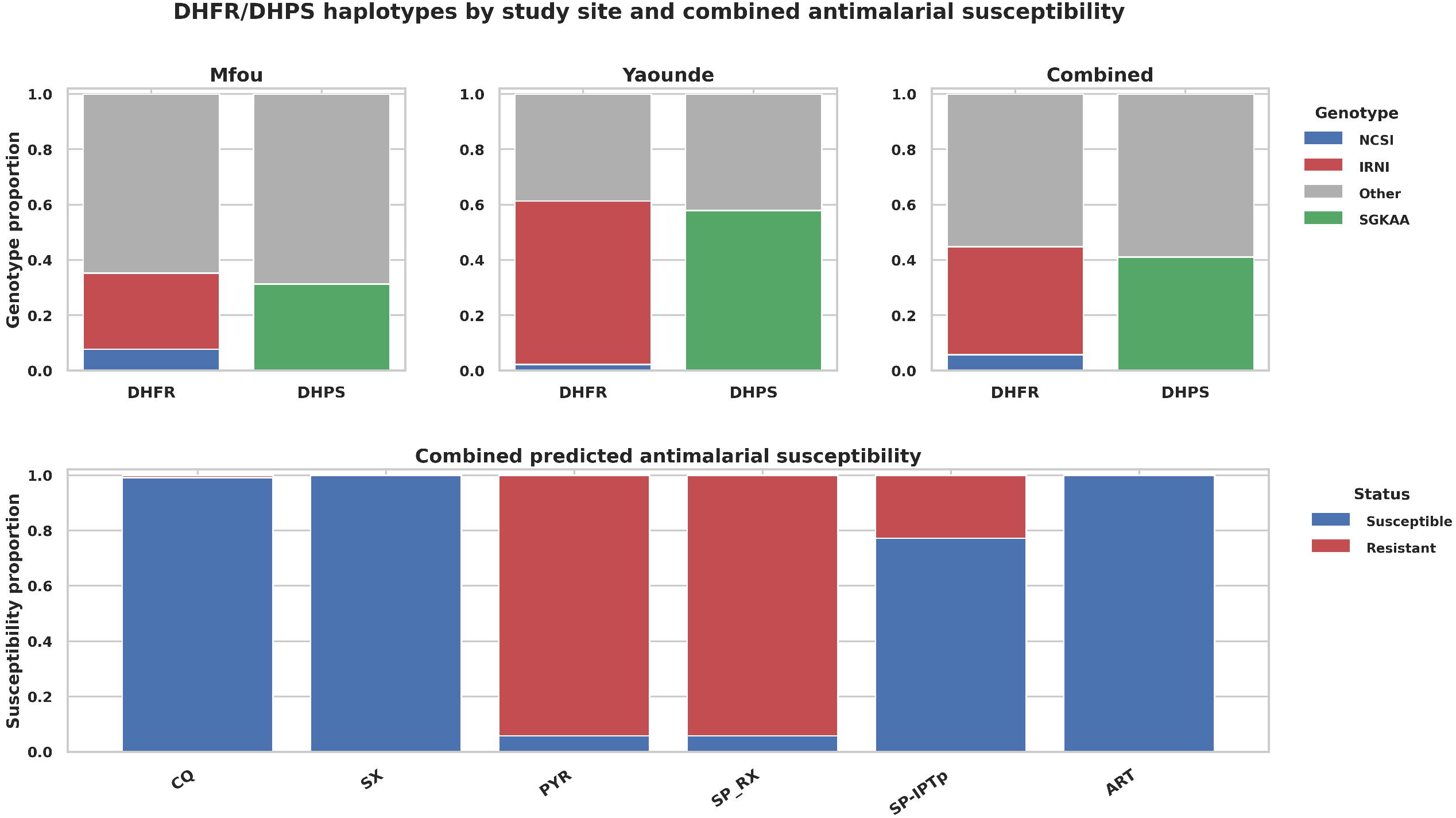
*pfdhfr* and *pfdhps* haplotypes and inferred antimalarial resistance frequencies. CQ: chloroquine, SX: sulfadoxine, PYR: pyrimethamine, SP.RX: combination sulfadoxine-pyrimethamine (SP) as treatment for symptomatic malaria, SP.IPTp: combination SP for intermittent preventive therapy in pregnancy, ART: artemisinin.

### Vaccine targets genetic diversity among clinical *P. falciparum* isolates

Genetic diversity of the targeted *pfcsp* vaccine gene varied significantly across urban Yaounde HDs and rural Mfou HD in the Centre region of Cameroon, with urban Yaounde HD harboring most of the genetic variants at this locus. A total of 1928 genetic variants (including 1804 SNPs and 124 INDELs) were found at the *pfcsp* locus in clinical *P. falciparum* isolates circulating in urban Yaounde HDs (1204 variants: 1117 SNPs, 87 INDELs) and rural Mfou HD (724 variants: 687 SNPs, 37 INDELs) (Figure 5). This high number of variants suggests important antigenic diversity that may affect vaccine performance in people receiving *Pfcsp-*associated malaria vaccines. Partial functional interpretation of the epitope regions in *pfcsp* C-terminal domain revealed a highly polymorphic region with 39 missense mutations causing amino-acid changes. The Th2R (311KHIKEYLNKIQNSL327) epitope segment exhibited commonly found substitutions at varying frequencies including N321K (57%), K317E (46%), K314Q (33%), E318K (33%), K322T (27%), E318Q (25%), N298K (19%) and L327I (19%). Despite their functional importance, these mutations were found not yet fixed in the study populations, indicating ongoing diversification. Other rare mutations being established within the populations were observed at low frequencies including A299G (3%), K322R (5%), S301G (2%), A302G (2%), A392P (1%), V303E (1%), K317T (3%), L320I (2%), K322E (1%) and K322I (4%). These low frequency variants likely correspond to emerging antigenic changes that may influence future vaccine escape. In the Th3R (352NKPKDELDYAND367) segment, commonly existing missense substitutions included A361E (47%) and E357Q (42%) which constituted transitional mutations being fixed in the populations. Low frequency substitutions of this epitope segment included N352D (7%), D359N (6%), N352S (4%), P354S (5%), D356N (3%), and A361T (1%). The direct effect of these genetic substitutions on *pfcsp* gene functionality and associated vaccine efficacy was not assessed in this study. However, their presence constitutes an important basis for evaluating the performance of malaria vaccines being implemented in the study sites.

**Figure 5:**
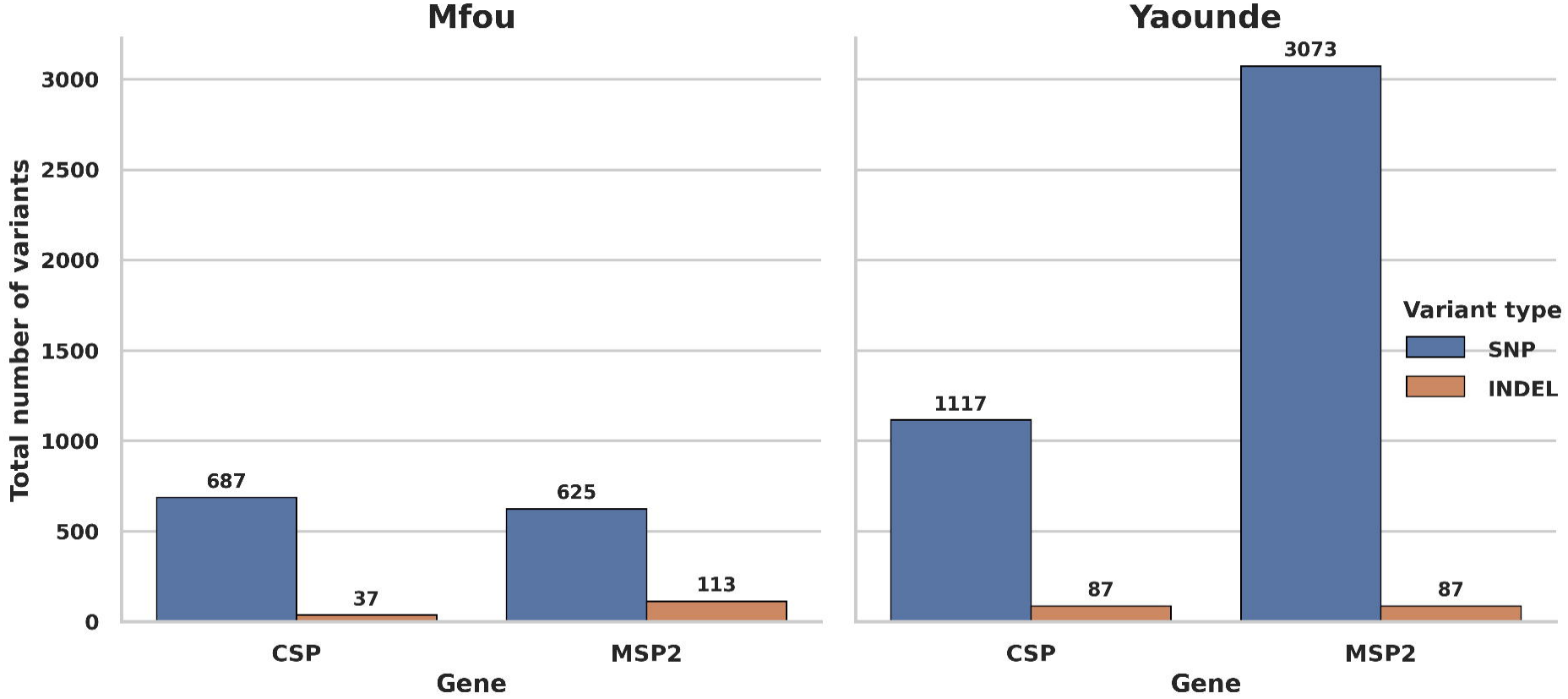
Variants distribution across DRAG2 targeted vaccine targets in clinical *P. falciparum* isolates.

**Figure 6:**
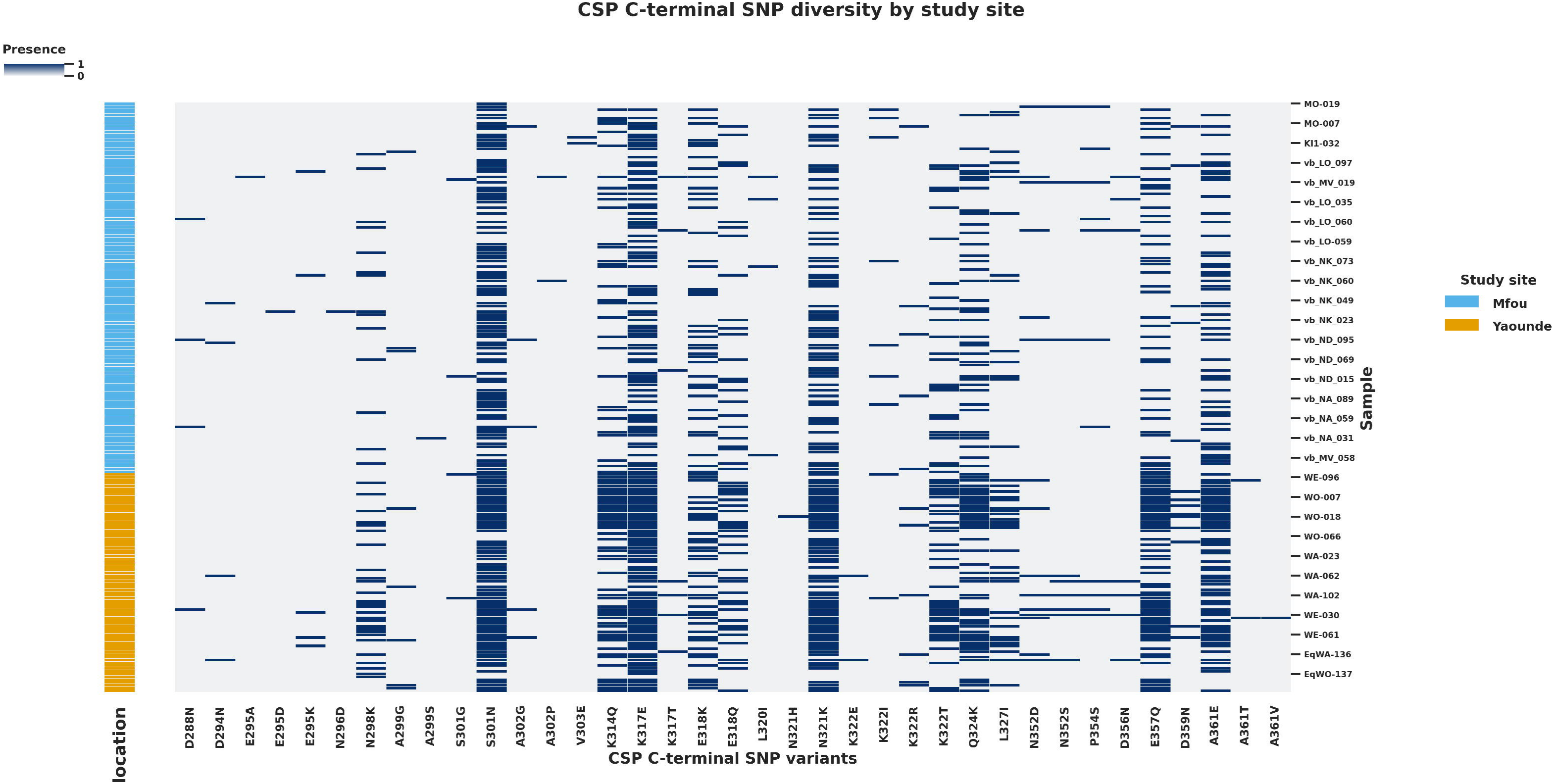
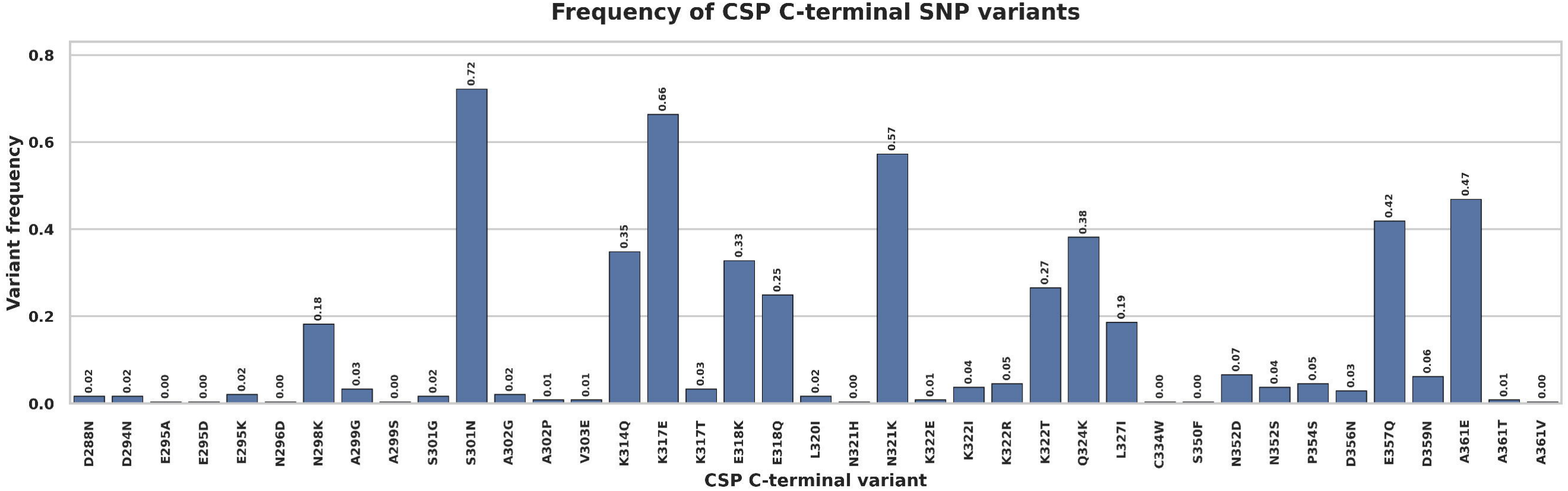
distribution of missense mutations across the *Pfcsp* C-terminal domain in clinical *P. falciparum* isolates. A: heat map distribution of variants across the two study sites; B: Frequency distribution of top significant variants.

The *msp2* locus in clinical *P. falciparum* isolates was found to be more polymorphic than the current *pfcsp* vaccine target, with 3898 genetic variants (including 3698 SNPs and 200 INDELs). Genetic variation at this locus varied significantly between the two study sites including 3160 variants (3073 SNPS and 87 INDELs) detected in urban Yaounde HD and only 738 variants (625 SNPs and 113 INDELs) in the rural communities of Mfou HD. Being directly associated with parasite multiplicity of infection (MOI), the variation in *msp2* gene between the two study sites may likely reflect the strong antigenic diversity of *msp2*, as well as the contrasting transmission dynamics between urban and rural settings in Centre Cameroon region, with urban setting harboring more diversified parasites.

### Comparative analysis of drug resistance markers and antigen diversity in DRAG2 dataset and African reference populations

*pfcrt* K76T was carried by 1 of 189 evaluable DRAG2 samples (0.5%) against 171 of 261 (65.5%) in Pf8 Cameroon, a difference of 65.0 percentage points (95% CI -70.5 to -58.6; p = 5.1e-55). The read-level haplotype agreed: CVMNK in 188 of 189 DRAG2 samples, against CVIET in 171 of 261 Pf8 Cameroon samples. The linked substitutions I356T (1.7% against 52.5%) and R371I (1.7% against 65.8%) fell the same way, and all passed the Bonferroni threshold (Figure 7). The decline of *pfcrt* mutations is regional in the African continent. For instance, similar to Cameroon that exhibited significant lower frequencies of chloroquine resistance between 2010 and 2023 and over the same period, K76T mutation fell from 71.6% to 26.2% in the Democratic Republic of the Congo and from 72.4% to 38.3% in Nigeria (Figure 7). Overall prevalence of antimalarial drug resistance markers in the DRAG2 cohort and in MalariaGEN Pf8 dataset is provided as supplementary information in SI.Table 1.

**Figure 7:**
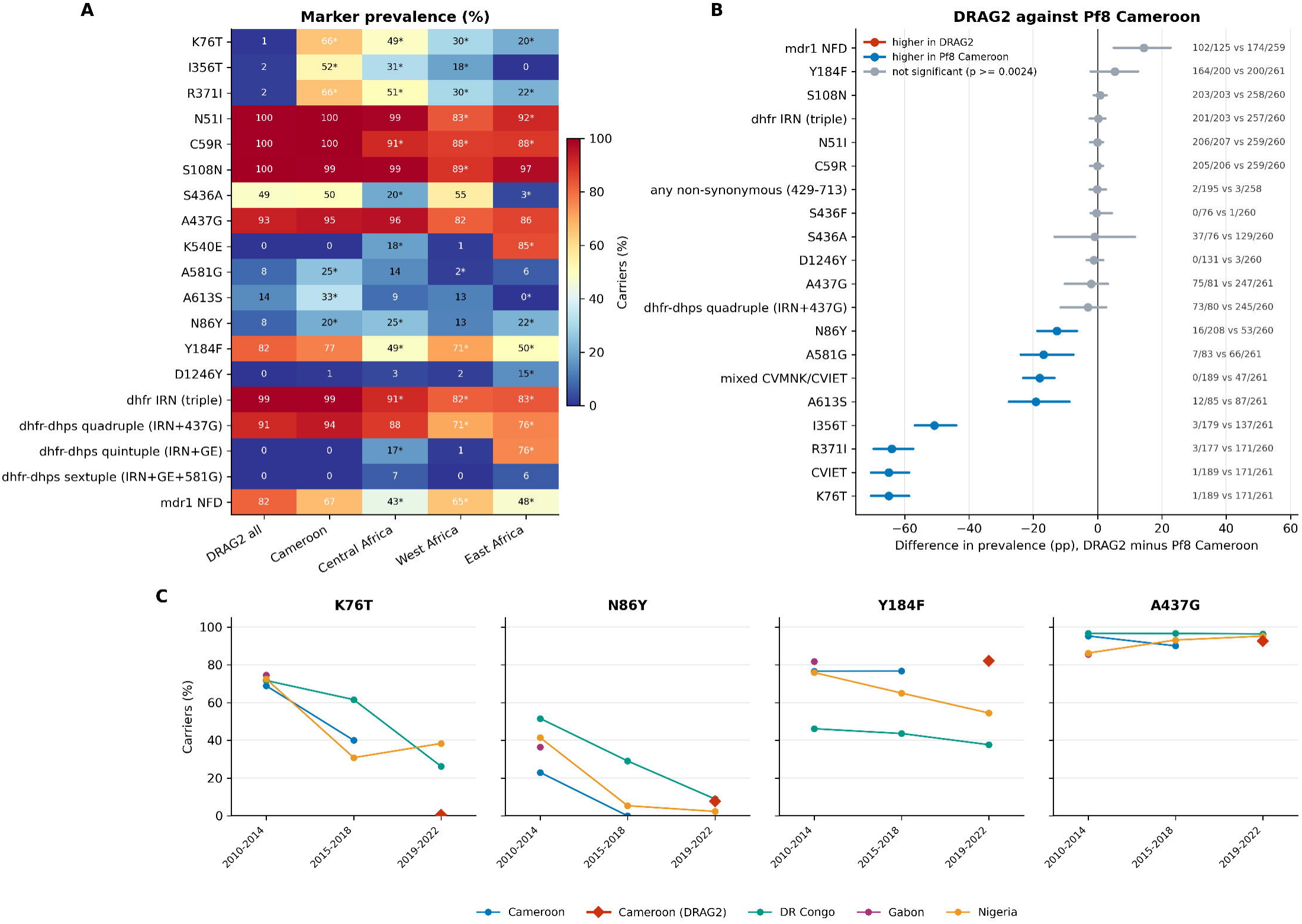
Distribution and temporal dynamics of molecular markers associated with antimalarial drug resistance in African *Plasmodium falciparum* populations. (A) Heatmap showing the prevalence of key resistance-conferring mutations and composite haplotypes across the DRAG2 dataset and African subregions. Asterisks denote statistically significant differences in prevalence compared with the DRAG2 dataset. Abbreviations: mdr1 NFD = N86Y/Y184F/D1246Y haplotype; dhfr IRN = N51I/C59R/S108N triple-mutant haplotype; dhfr-dhps quadruple, quintuple and sextuple haplotypes comprise the indicated combinations of dhfr and dhps resistance mutations. (B) Forest plot comparing marker prevalence between DRAG2 and the Pf8 Cameroon dataset, expressed as differences in prevalence (percentage points) with Newcombe 95% confidence intervals. The figures on the right are carriers over evaluable samples in DRAG2 and Pf8 Cameroon, respectively (C) Temporal trends in key antimalarial resistance markers across Cameroon and the neighbour countries from 2010 to 2022. The plots illustrate similar trends of chloroquine/amodiaquine resistance markers (pfcrt K76T and mdr1 N86Y/Y184F) and sulfadoxine-pyrimethamine resistance marker dhps A437G across Central and West Africa.

Antifolate markers were near fixation across the African sub-regions. *pfdhfr* N51I, C59R and S108N were each present in 99 to 100% of evaluable samples and the IRN triple mutant in 201 of 203 (99.0%), none differing from Pf8 Cameroon, while *pfdhps* A437G reached 92.6%. *pfdhps* K540E was absent (0 of 86) in DRAG2 dataset, as in Pf8 Cameroon and West Africa but not East Africa (85.1%), so the quintuple and sextuple *dhfr-dhps* genotypes were also absent, against 75.6% and 5.9% in East Africa. *pfdhps* A581G (8.4% against 25.3%; p = 0.0007) and A613S (14.1% against 33.3%; p = 0.0005) were significantly lower in DRAG2 data than in Pf8 Cameroon after correction (Figure 7).

*pfmdr1* N86Y was carried by 16 of 208 samples (7.7%) in DRAG2 data against 53 of 260 (20.4%) in Pf8 Cameroon (p = 0.0001). The NFD genotype, selected by artemether-lumefantrine, was higher in DRAG2 (81.6% against 67.2%), but at p = 0.0035 it does not pass the threshold of 0.0024 and is reported as a trend. The Y184F mutation did not differ significantly between the two Cameroon datasets. Two of 195 evaluable DRAG2 samples carried a non-synonymous *pfk13* change over the window covered by both datasets, codons 429 to 713, both V589I, which is on neither the WHO validated nor the candidate list (https://www.who.int/teams/global-malaria-programme/surveillance/malaria-threats-map). No *pfk13* validated marker was found in DRAG2 or in Pf8 Cameroon (SI.Table 2).

The two platforms agreed on near-zero diversity in the conserved domains of *pfcsp* and *pfmsp2* gene, with no variable site in the *pfcsp* N-terminal or the *pfmsp2* conserved N-terminal in either dataset, which indicates that the nanopore calls are not generating spurious variants. In the *pfcsp* C-terminal region, the domain the RTS,S/AS01 and R21/Matrix-M vaccines are built from, nucleotide diversity per site was 0.0156 in DRAG2 against 0.0195 in Pf8 Cameroon. Over the Th2R and Th3R epitopes, DRAG2 carried 54 haplotypes among 171 samples against 58 among 258, with haplotype diversity of 0.950 and 0.955; the 3D7 vaccine haplotype was carried by 2.3% and 3.9% respectively (SI.Figure 1). The most frequent C-terminal substitutions in DRAG2, S301N, K317E, N321K, E357Q and A361E, tracked their frequencies in Pf8 Cameroon. In the central repeats the datasets diverged, DRAG2 reporting about eight times the diversity of Pf8 in *pfcsp* and six times in *pfmsp2* (SI.Figure 1). These are tandem repeats that short reads cannot place, so the difference likely lies between the sequencing platforms rather than between the parasite populations.

## Discussion

Despite scale-up of WHO control measures, malaria surveillance in Cameroon remains limited with lack of routine molecular data from the field and sophisticated infrastructure to track parasites nationwide. The DRAG2 ONT multiplex amplicon-sequencing panel has been designed as an adequate, affordable and real-time field deployable tool for routine malaria monitoring to support early detection of drug resistance and potential vaccine escape, improve patient treatment, inform public health responses and control strategies. This tool was applied on clinical samples from the urban Yaounde HDs and rural Mfou HD in the Centre region of Cameroon to monitor *Plasmodium* genetic diversity and the mechanisms of selected antimalarial resistance markers.

The panel produced high throughput data across clinical dried blood spots and whole venous blood samples with an average of 85.96% passed reads and 72.93% bases for DBS, and 79.04% passed reads and 63.39% passed bases for VB specimens; providing enough genomic sequences for *Plasmodium* genome coverage and variant analysis. These throughputs matched previous reports on the applicability of the DRAG2 sequencing panel on clinical samples and they further support its expansion to malaria endemic sites primarily driven by *P. falciparum* [15, 23]. Although parasite molecular analysis and coverage can be achieved down to the lowest parasitemia with venous blood samples, the panel exhibited a minimum parasitemia threshold of 40 parasites per 200 WBCs for clinical DBS samples; supporting previous investigations in Ghana [15, 23]. The DRAG2 multiplexed sequencing panel can be used to genotype a wide range of drug resistance markers, vaccine target antigens and distinguish different Plasmodium species. For the purpose of this work, emphasis was laid on drug resistance markers and vaccine antigen diversity, while the capability of DRAG2 sequencing panels to identify various *Plasmodium* species will be discussed in a subsequent article.

The multiplexed sequencing panel identified 13 non-synonymous, functional mutations in *pfdhfr* (C59R, N51I, S108N, I164L); *pfdhps* (A437G, S436A, S436F); *pfmdr1* (N86Y, Y184F, S1034C, N1042D, and D1246Y) and *pfcrt* (K76T) targeted drug resistance markers; with very high prevalence of *pfdhfr* mutations associated with pyrimethamine resistance with most mutations (S108N and C59R) almost fixed in the study sites, while the N51I mutation is undergoing transitionary establishment in the sites. Key *pfdhfr* and *pfdhps* stable mutation frequencies in both study sites were closely similar between DBS and venous blood samples, supporting the applicability of both sample types in screening antimalarial drug resistance based upon the DRAG2 multiplex sequencing panel. Comparison of DRAG2 data with MalariaGEN Pf8 Cameroon dataset further confirmed the widespread establishment of antifolate resistance markers in Cameroon. The prevalence of the major *pfdhfr* mutations N51I, C59R and S108N, together with the *dhfr* IRN triple mutant haplotype, did not differ significantly between DRAG2 and Pf8 Cameroon populations, suggesting long-term persistence of pyrimethamine resistance-associated genotypes. Likewise, the high prevalence of *pfdhps* A437G was consistent between datasets. However, *pfdhps* A581G and A613S occurred at significantly lower frequencies in DRAG2 than in Pf8 Cameroon, likely due to temporal and/or geographical variation in secondary sulfadoxine-resistance markers within Cameroon. Although the S108N mutation primarily drives parasite in vivo and in vitro resistance to pyrimethamine, the other detected functional variants at *pfdhfr* locus likely increase the level of in vivo and in vitro resistance to pyrimethamine and SP [39]. Altogether, these mutations likely affect the efficacy of Sulfadoxine-pyrimethamine (SP) combination, which has been used in the country for over three decades as front line treatment for uncomplicated malaria infections in pregnancy (IPTp) and infants (IPTi); and as a pillar for seasonal malaria chemoprevention (SMC) in the Northern Cameroon region. The *pfdhps* A437G substitution primarily drives resistance to sulfadoxine antimalarial in clinical *P. falciparum* species, while other observed mutations at this locus including S436A/F, K540E, A581G and A613S/T play a secondary role in sulfadoxine-associated resistance by altering dihydropteroate synthase binding affinity and stabilizing resistant haplotypes [40, 41].

The quadruple *pfdhfr* mutant haplotype IRNI (N51I, C59R, S108N, I164L) was the most common, while the wild type NCSI haplotype was rare in both urban and rural communities in the Centre region of Cameroon. Likewise, the *pfdhps* haplotype SGKAA (S436A, G437, K540, A581, A613), which carries the single A437G mutation, dominated across the study sites. This high prevalence of the combined *pfdhfr* IRNI and *pfdhps* SGKAA haplotypes is strongly linked to reduced effectiveness of SP in endemic areas. Despite the dominance of resistant haplotypes, the presence of the susceptible *pfdhfr* NCSI haplotype in rural Mfou HD indicates that SP may still retain partial effectiveness for intermittent preventive treatment in pregnancy. These findings are consistent with increased SP resistance from most malaria endemic countries in Africa [18, 42–48]. The results further support the adoption of alternative treatment protocols such as those based upon artemisinin combinations to overcome SP resistance in *P. falciparum* malaria endemic regions. The regional comparison also highlighted important spatial differences in advanced SP resistance haplotypes across Africa. Although the *dhfr-dhps* quadruple mutant remained highly prevalent in Cameroon and other African regions, the absence of *pfdhps* K540E in the DRAG2 cohort prevented the emergence of the quintuple and sextuple mutant genotypes that are strongly associated with high-level SP resistance. In contrast, these haplotypes were common in East African populations, where K540E approached fixation. These findings support previous observations that Central and West African *P. falciparum* populations follow a distinct evolutionary pathway of SP resistance compared with eastern Africa.

ACTs constitute the first line treatment strategies for uncomplicated malaria in Cameroon with three partners including artemether-lumefantrine (AL), artesunate-amodiaquine (AS/AQ), and dihydroartemisinin-piperaquine (DHAPPQ) [49, 50]. The *pfmdr1* N86Y mutation which can influence the *Plasmodium* in vitro susceptibility to Artemisinin partner drugs including amodiaquine, mefloquine, lumefantrine and piperaquine was found in both study communities in the Centre region of Cameroon at frequencies below 10%, suggesting that although the mutation is present, it is not yet widespread, and ACT partner-drug pressure has not been strongly selected for the 86Y allele in these communities. In contrast, the *pfmdr1*Y184F mutation constituted the predominant mutation in urban Yaounde HD and rural Mfou HD along with rarely distributed N1042D and D1246Y mutations. This Y184F mutation is well established in Cameroonian parasite populations with increased prevalence since 2010. Although the NFD haplotype, commonly selected following artemether-lumefantrine treatment, was more frequent in DRAG2 than in Pf8 Cameroon, this difference did not remain significant after multiple-testing correction, suggesting a possible trend rather than definitive evidence of increasing drug selection. This pattern revealed that although N86Y remains uncommon, Y184F is widely established in the Centre region of Cameroon, which may likely indicate ongoing selection pressure from ACT partner drugs with different mutations rising on *pfmdr1* gene. Continuous surveillance is recommended to support early detection of shifts in allele frequencies that could signal emerging lumefantrine tolerance, ensuring timely adjustments to malaria treatment policies in Cameroon. Interestingly, the significantly lower prevalence of N86Y in DRAG2 relative to Pf8 Cameroon further supports a decline of this mutation over time in the country. However, with the observed predominance of the NFD haplotype, the current data likely suggest continued selection of parasite populations associated with ACT partner-drug exposure while remaining below levels currently associated with widespread clinical ACT failure. Notably, no candidate or validated mutations in the *pfkelch13* propeller domain associated with artemisinin resistance were identified in either site, and a 100% susceptibility pattern of artemisinin was observed, which goes in line with results obtained in Ghana [15] and in Cameroon [18], indicating that the artemisinin component of ACTs remains effective for now. Only two DRAG2 isolates carried the non-synonymous substitution V589I, a variant that is not classified among WHO validated or candidate artemisinin-resistance markers. However, the co-occurrence of *pfcrt* K76T and *pfmdr1* mutations (widespread Y184F mutation and the presence of N86Y) highlights the need for continued molecular surveillance; as selection pressure on partner drugs could likely contribute to ACT treatment failure in Cameroon, as already reported in parts of East and West Africa [51–53].

The *pfcrt* K76T mutation driving resistance to chloroquine or cross-resistance mechanisms to amodiaquine and quinine was found at very low frequencies in both urban Yaounde HDs and rural Mfou HD in the Centre region of Cameroon. Although chloroquine has been withdrawn as first-line treatment in Cameroon following the widespread emergence of resistance and was replaced by alternative drugs such as amodiaquine, sulfadoxine-pyrimethamine and later Artemisinin combination therapies, the continued detection of K76T suggests incomplete recovery of chloroquine susceptibility in both study settings. While some studies have proposed reconsidering the use of chloroquine for the treatment of malaria [54, 55], the persistence of K76T in these settings argues for caution. This finding aligns with reports of persistent K76T alleles years after drug withdrawal in other African settings [56]. A predominantly chloroquine-susceptible genotypic profile was inferred in this study with similar trends observed in Cameroon and Rwanda [18, 19]. A more striking reduction in chloroquine-resistance markers was observed between 2010 and 2023. In fact, although K76T occurred in only 0.5% of DRAG2 samples, it was present in approximately two-thirds of Pf8 Cameroon isolates. Similar declines were observed for the linked *pfcrt* substitutions I356T and R371I. Temporal comparisons with datasets from the Democratic Republic of the Congo and Nigeria likewise demonstrated substantial declines in K76T prevalence between 2010 and 2023, supporting a broader continental recovery of chloroquine susceptibility following withdrawal of chloroquine drug pressure before 2010. These findings suggest that chloroquine-resistant parasite populations have continued to contract across Africa, although low-frequency resistant alleles persist and warrant ongoing surveillance.

DRAG2 assessed the genetic diversity of *P. falciparum* circumsporozoite protein gene (*Pfcsp)* and merozoite surface protein genes *(pfmsp2)* in clinical samples from the Centre region of Cameroon to monitor vaccine-related genes, including the recent validated WHO RTS,S/AS01 and R21 vaccines now being deployed across malaria endemic regions in Africa. *Pfcsp* C-terminal domain was highly polymorphic, especially within the immunogenic regions encompassing the Th2R and Th3R epitope regions recognized by CD4+ and CD8+ T cells. Cameroon was among the first countries to introduce malaria vaccination into its expanded programme on Immunization in 2021, and by 2024 had rolled out all four doses of the RTS,S vaccine across the 42 selected high risk health districts in all ten regions of the country, including the Mfou HD in the Centre region.

The Th2R epitope domain revealed highly distributed missense mutations (S301N, N321K, K317E, K314Q, E318K, K322T, E318Q, N298K and L327I) previously associated with functional variations in pfcsp gene. Similarly, to Th2R, the Th3R domain was highly polymorphic with key reported functional mutations being N352D, E357Q and A361E. This pattern matched previous reports from rural communities in Cameroon [18, 26] and other endemic regions of Africa where *pfcsp* polymorphism is strongly concentrated within these epitope regions [15, 57–59]. The high number of genetic variants identified suggests important antigenic diversity that could influence the performance of *pfcsp*-based malaria vaccines in areas where vaccination is being rolled out. However, the direct functional impact of these SNPs was not assessed, indicating the need for further evaluation. Concordant patterns of diversity in the biologically important C-terminal region of *pfcsp* existed between current data and those reported in pf8 Cameroon dataset, including similar nucleotide diversity, haplotype diversity and frequencies of the most common amino-acid substitutions as reported recently [26] . The 3D7 vaccine haplotype was uncommon in both datasets, occurring in less than 4% of isolates; suggesting that the nanopore-based DRAG2 platform accurately captures naturally circulating vaccine-antigen diversity while confirming the extensive polymorphism of the Th2R and Th3R epitopes among Cameroonian parasite populations.

The DRAG2 sequence analysis findings revealed two diversity patterns of *pfmsp2* gene between urban Yaounde HDs and rural Mfou HD in the Centre region of Cameroon with most genetic variants found in urban localities. These variants were mainly SNPs and INDELs, indicating structural changes at the *pfmsp2* locus among circulating *P. falciparum* parasites. Previous studies have linked such variation to the presence of multiple parasite clones infecting individuals, which helps the parasite evade the host immune system [60, 61]. This diversity pattern complements our findings on *Pfcsp* and it reinforces the idea that both drug resistance genes and vaccine related antigen genes targeted with DRAG2 showed important genetic variation across communities in the Centre region of Cameroon, with parasite reduced susceptibility to SP combinations. The substantially greater diversity detected by DRAG2 in the repetitive central regions of both genes likely reflects the improved ability of long-read sequencing to resolve tandem-repeat structures that are difficult to reconstruct using short-read sequencing approaches.

## Conclusion

The DRAG2 multiplexed amplicon-sequencing panel demonstrated high sensitivity for detecting key mutations associated with antimalarial drug resistance and polymorphic diversity of vaccine-related antigens in clinical *P. falciparum* samples from the Centre Cameroon region. The detection of key functional mutations in *pfcrt, pfmdr1, pfdhfr* and *pfdhps*, along with the absence of validated Artemisinin resistance markers, confirmed ongoing efficacy of Artemisinin-based combination therapies while highlighting widespread resistance to former first-line drugs and reduced susceptibility to sulfadoxine-pyrimethamine. The findings highlighted a high frequency of *dhfr* IRNI and *dhps* SGKAA haplotypes which likely signals the need for continuous monitoring of SP, a critical intervention antimalaria for IPTp, IPTi and SMC in Cameroon. Beyond drug resistance, DRAG2 revealed a substantial genetic diversity in *pfcsp* and *pfmsp2*, highlighting the importance of incorporating parasite population structure into vaccine design and post implementation evaluation to ensure broad coverage. The results support the deployment of DRAG2 as a field-adapted genomic surveillance tool to monitor emerging resistance, track vaccine-relevant parasite diversity, and inform evidence-based malaria control strategies in Cameroon and other African endemic settings. Its implementation will likely enable early detection of emerging resistance, inform timely updates to treatment policies, and provide essential baseline data to support vaccine implementation and evaluation.

## Data Availability

All data supporting this study findings are included in the manuscript and its supporting information files. All reads have been submitted to ENA/EBI under project number PRJEB127673 (ERP207150) to support global research on malaria.

https://www.ebi.ac.uk/ena/browser/view/ERP207150

## Acknowledgements

The authors wish to thank the members of Mfou community and Yaounde Health Districts for participating in the study.

## Authors’ contributions

**FAB**: investigation, methodology, data curation, writing original draft**; HAA**: investigation, methodology, data curation; **JLTK**: investigation, methodology, data curation; **AJRH**: investigation, methodology; **RNT**: conceptualization, funding acquisition, methodology, investigation; **KG:** data curation, data analysis and visualization, validation; **JKC**: methodology, investigation; **JGT**: methodology, investigation; **LFE**: methodology, investigation; **PG**: methodology, investigation; **FN**: funding acquisition, administration; **LN**: funding acquisition, administration; **VBP**: funding acquisition, administration, supervision; **WFM**: administration, supervision; **RGL**: administration, supervision; **SMG**: methodology, administration, supervision; **LA**: administration, methodology, supervision **CVA**: funding acquisition, methodology, supervision; **LAE**: funding acquisition, supervision, methodology; **JDB**: conceptualization, funding acquisition, administration, supervision; **WLH**: conceptualization, funding acquisition, methodology, investigation, supervision, validation; **FZ**: conceptualization, funding acquisition, administration, investigation, methodology, data curation, validation, data analysis and visualization, supervision, writing original draft. All authors reviewed and approved the final manuscript.

## Availability of data and material

All data supporting this study’s findings are included in the manuscript and its supporting information files. All reads have been submitted to ENA/EBI under project number PRJEB127673 (ERP207150) to support global research on malaria.

## Consent for publication

Not applicable

## Supplementary Information

**SI.Table 1:** Prevalence of antimalarial drug resistance markers in the DRAG2 cohort and in MalariaGEN Pf8. Carriers over evaluable samples, percentage in brackets. The difference, confidence interval, P-value and significance refer to DRAG2 against Pf8 Cameroon. Significant means the P-value passes the Bonferroni threshold of 0.0024 set by the 21 informative tests of that comparison.

**SI.Table 2:** Non-synonymous *pfk13* changes over codons 429 to 713 across DRAG2 and pf8 datasets, with their WHO status.

**SI.Figure 1:** Diversity of the vaccine candidate antigens *csp* and *msp2 across DRAG2 and pf8 MalariaGen datasets*. (A) Nucleotide diversity per site in each protein domain. (B) Number of distinct haplotypes, haplotype diversity and the share identical to the 3D7 vaccine strain, over the *csp* Th2R and Th3R epitopes. (C) The most frequent amino acid changes in the *csp* C-terminal region, ordered by their frequency in DRAG2.

---

