## Supplementary figures and images for "An expanded amplicon-based (DRAG2) surveillance of *Plasmodium falciparum* drug resistance and antigen diversity in the Centre region of Cameroon"

### SI.Figure1

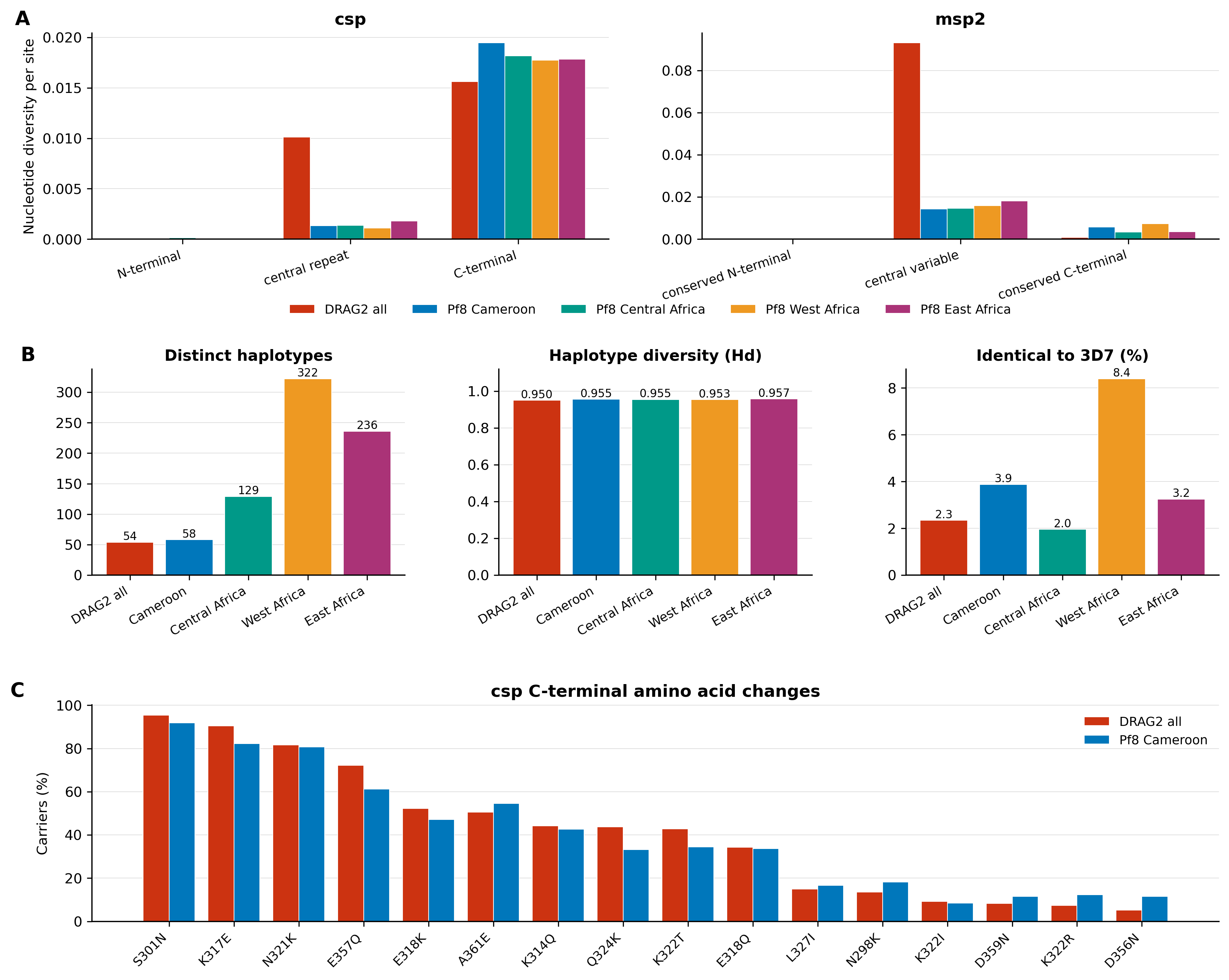
